# State-Level Hypertension Burden and Undiagnosed Fraction in the United States: Racial Disparities and Geographic Variation, 1999-2023

**DOI:** 10.64898/2026.12.22.26371205

**Authors:** Chenrui Li, Fan Hu

## Abstract

**Background:** Diagnosed hypertension is widely used for state surveillance, but cannot distinguish lower disease burden from incomplete detection. This distinction guides prevention, screening, and health-system outreach.

**Methods:** Cross-sectional modeling study combining measured blood pressure data from NHANES (1999-2023; 61,741 adults) with BRFSS self-reported diagnosed hypertension data (1999-2023; approximately 4.9 million adults). NHANES calibration models estimated diagnosis probability among adults with measured hypertension; Bayesian spatiotemporal models generated state-year estimates.

**Results:** National age-standardized total hypertension prevalence increased from 33.8% (95% uncertainty interval [UI], 32.8%-34.9%) in 1999 to 36.1% (95% UI, 35.1%-37.2%) in 2023, while diagnosed prevalence increased from 24.8% (95% UI, 23.9%-25.8%) to 31.2% (95% UI, 30.1%-32.3%). The undiagnosed fraction declined from 26.4% (95% UI, 22.6%-30.1%) to 13.5% (95% UI, 10.2%-17.3%). In 2023, total prevalence was highest among non-Hispanic Black adults (female, 48.6% [95% UI, 47.5%-49.7%]; male, 55.0% [95% UI, 53.8%-56.1%]). The Black-White total-prevalence gap widened from 14.8 to 16.7 percentage points among females and from 15.6 to 17.6 percentage points among males. State-level total prevalence in 2023 ranged from 21.6% to 66.0% across state and demographic groups.

**Conclusions:** From 1999 to 2023, modeled estimates suggest a substantial national decline in the undiagnosed fraction of hypertension despite modest growth in total prevalence. Persistent racial and geographic differences indicate that improved detection has not eliminated unequal burden. State surveillance that separates total prevalence from diagnosed prevalence may better identify where screening, prevention, and treatment resources are needed.

**Research Perspective:**

- By integrating BRFSS and NHANES, this study provides the first concurrent state-level estimates of total, diagnosed, and undiagnosed hypertension in the United States, revealing a persistent “Hypertension Belt” across the South and Appalachia and an unexpectedly high undiagnosed fraction of 20.6% among non-Hispanic White males, a group traditionally regarded as low-risk.
- These findings challenge the foundational health-policy assumption that expanding insurance coverage automatically improves disease detection, as evidenced by a transient rise in undiagnosed hypertension following Medicaid expansion, underscoring that coverage access does not equate to effective clinical engagement.
- Future research and health-system implementation should rigorously evaluate which structural interventions—spanning community-based screening programmes, mobile diagnostic units, and federal upstream policies—can effectively convert insurance enrolment into equitable hypertension detection and control.

## Introduction

Hypertension remains the leading modifiable risk factor for cardiovascular disease, stroke, heart failure, and chronic kidney disease in the United States.[1] Despite decades of clinical and public health interventions, hypertension affects nearly half of U.S. adults and drives substantial healthcare utilization and hundreds of billions of dollars in annual medical expenditures.[1–4] This burden is unequally distributed across the population. National analyses have documented substantial racial and ethnic disparities in hypertension prevalence, awareness, treatment, and control; notably, non-Hispanic Black adults experience earlier disease onset and higher lifetime burden than other demographic subgroups.[5–7] Increasingly, evidence suggests that these disparities are not merely clinical but are driven by social determinants—including residential and community-level inequities—that shape cardiovascular risk beyond individual-level characteristics.[8, 9] Effectively addressing these persistent disparities requires high-resolution data to identify where and for whom intervention is most urgently needed; however, critical surveillance gaps persist.

Despite national surveys indicating that nearly half of U.S. adults have hypertension,[3] state-level variation exceeds 15 percentage points (ranging from 24.6% in Colorado to 40.6% in Mississippi in 2021).[10] These data derive from systems with fundamental methodological trade-offs. The Behavioral Risk Factor Surveillance System (BRFSS) provides annual state-level data but relies on self-reported diagnosis,[11] whereas the National Health and Nutrition Examination Survey (NHANES) offers gold-standard assessments but lacks geographic granularity.[12] Consequently, current frameworks remain unable to jointly quantify diagnosed prevalence and the hidden burden of undiagnosed hypertension at the state level over long time horizons. The latter is estimated to account for approximately 10% to 12% of U.S. adults (representing nearly one-fifth of all hypertension cases).[13–15] Moreover, few studies have integrated intersectional racial and ethnic stratification with longitudinal state-specific projections.[16] This lack of granular evidence hampers precision public health strategies tailored to the unique geographic and structural drivers of hypertension inequities.[17]

The temporal evolution of hypertension inequities remains inadequately understood.[18] Over the past two decades, the U.S. cardiovascular landscape has been shaped by divergent trajectories: while clinical management has improved—with the undiagnosed fraction declining from 46.4% to 41.5% and uncontrolled rates among treated individuals falling from 74.7% to 63.9%—overall prevalence has remained stubbornly high at 45%–50%.[19] This disconnect suggests that individual-level clinical advances have not translated into population-level reductions in disease burden. The expansion of health insurance coverage under the Affordable Care Act (ACA) presents a natural experiment for evaluating the hypertension care cascade.[20–22] However, without longitudinal, state-level evidence tracking both diagnosed and undiagnosed populations, the effects of these structural shifts on geographical and racial disparities remain unclear. To address these surveillance gaps, we therefore integrated NHANES and BRFSS data to estimate age-standardized total hypertension prevalence, diagnosed hypertension prevalence, and the undiagnosed fraction stratified by race and ethnicity, state, sex, and age from 1999 to 2023, with forecasts through 2035. Additionally, we conducted supplementary evaluations of income-related inequalities and forecast validations, alongside exploratory analyses to examine associations between these trends and state-level Medicaid expansion. This study aims to provide the high-resolution evidence necessary to inform precision public health strategies and mitigate geographic and racial disparities in hypertension burden.

## Methods

### Study Design and Data Sources

We conducted a repeated cross-sectional analysis integrating the Behavioral Risk Factor Surveillance System (BRFSS, 1999–2023) and the National Health and Nutrition Examination Survey (NHANES, 1999–2023). BRFSS provided annual state-level self-reported diagnosed hypertension data, and NHANES provided nationally representative standardized blood pressure measurements and prescription medication container inspection data. The combined sample included 4,904,772 BRFSS participants and 61,741 NHANES participants aged ≥20 years.

We estimated state-year hypertension burden stratified by race and ethnicity, sex, and age group, with projections through 2035. Supplementary income-stratified analyses informed inequality metrics. This study adheres to the STROBE reporting guideline and the Guidelines for Accurate and Transparent Health Estimates Reporting (GATHER) (eTable 1).[23] Survey characteristics and state coverage are detailed in eTables 3-5.

### Ethics

We conducted this study in accordance with the Declaration of Helsinki. NHANES protocols were reviewed and approved by the National Center for Health Statistics Ethics Review Board, and BRFSS was conducted under CDC institutional oversight.[24, 25] Study framework and data source characteristics appear in eFigure 1 and eTable 1, respectively.

### Outcome Definitions

In NHANES, total hypertension was defined as mean systolic blood pressure ≥140 mm Hg, mean diastolic blood pressure ≥90 mm Hg, or current antihypertensive medication use. In BRFSS, diagnosed hypertension was defined by self-reported clinician diagnosis (“Ever told you have high blood pressure?”). Undiagnosed hypertension prevalence was calculated as the difference between total hypertension and diagnosed hypertension. The undiagnosed fraction was defined as the proportion of adults meeting total hypertension criteria who reported no prior diagnosis.

NHANES modified blood pressure measurement protocols from the 2017–2018 cycle onward, necessitating a protocol-bridging calibration to convert oscillometric readings to auscultatory-equivalent values based on paired measurement data (Supplement 1). Because BRFSS lacked measured blood pressure, we developed an NHANES-based calibration model to estimate the probability of diagnosis given total hypertension.

### Study Population, Harmonization, and Standardization

We excluded participants younger than 20 years from both surveys. BRFSS analyses preserved complex survey design features, including weights, strata, and primary sampling units, for direct estimation steps.[26] Race and ethnicity were self-reported and harmonized to three mutually exclusive categories: Hispanic (any race), non-Hispanic Black, and non-Hispanic White, consistent with Office of Management and Budget standards. Age was grouped into 5-year intervals (20–24, 25–29,…, 80+). Income was harmonized across BRFSS questionnaire redesigns and used in supplementary inequality analyses (eTable 2).

All prevalence estimates were age-standardized to the GBD 2021 standard population following model estimation. Because BRFSS outcome availability and state coverage varied across selected years, we estimated complete annual series on a continuous 1999–2023 grid, treating unavailable subgroup-years as prediction nodes within the spatiotemporal model (eTables 3 and 3B).

### Statistical Framework

The analysis comprised three linked components: (1) NHANES-to-BRFSS calibration, (2) Bayesian spatiotemporal smoothing for historical estimation, and (3) ensemble forecasting through 2035. We used 1000 posterior draws for historical calibration and estimation, and 500 draws for forecasting. Uncertainty intervals represent the 2.5th-97.5th percentiles of the draw distributions. We defined significant change as a 95% UI for the change that did not cross zero. Analyses were performed in R version 4.4.2.

### Calibration Model

To bridge BRFSS diagnosed prevalence to total prevalence, we estimated the probability of diagnosis among adults with total hypertension in NHANES using a Bayesian model for P(diagnosed | total hypertension, covariates). Predictors included sex, race/ethnicity, income category, education, body mass index category, age, and calendar time. Posterior draws of diagnostic coverage were marginalized to BRFSS-compatible strata and applied to BRFSS cell-level diagnosed prevalence estimates to obtain total prevalence and undiagnosed fraction at the draw level.

### Spatiotemporal Estimation

We fitted separate Bayesian hierarchical spatiotemporal binomial models using Integrated Nested Laplace Approximation (INLA) for total and diagnosed hypertension prevalence. Spatial variation across US states was structured using Besag-York-Mollie 2 (BYM2) random effects, while temporal trends were modeled as a first-order random walk (RW1) on a complete annual grid from 1999 to 2023.[27, 28]

To accommodate intermittent BRFSS hypertension data (missing in 2006, 2008, 2010, 2012, 2014, 2016, 2018, 2020, and 2022) and variable state participation, we included prediction nodes for years without observations, treating these as missing in the likelihood but not in the linear predictor; this generated continuous annual prevalence series. Age-related patterns were captured using a second-order random walk (RW2) over age groups, with independent and identically distributed (iid) terms modeling race–income interactions. Posterior samples were drawn using inla.posterior.sample() for subsequent estimation.

### Forecasting and Validation

We forecasted total and diagnosed hypertension prevalence from 2024 through 2035 using a stacked ensemble framework with 12 submodels: 6 annualized rate-of-change models and 6 spline-based meta-regression models, each evaluated under recency weights. Submodels were fitted to observed-period annual series and validated on a held-out period; ensemble weights were assigned as 1/RMSE, normalized to sum to one. The primary validation split used 1999–2012 as training and 2013–2023 as validation. Forecasted undiagnosed prevalence and undiagnosed fraction were derived at the draw level from forecasted total and diagnosed components, enforcing logical constraints (total prevalence ≥ diagnosed prevalence; 0 ≤ undiagnosed fraction ≤ 1). The ensemble forecasting framework was adapted from Bayesian model averaging approaches used in chronic disease surveillance.[29]

### Disparity Metrics, Secondary Analyses, and Reporting

Supplementary race/ethnicity disparity summaries were quantified using two complementary summary metrics. The NH Black-NH White gap was defined as the absolute difference in prevalence between the NH Black and NH White groups. The race/ethnicity range was calculated as the difference between the maximum and minimum prevalence across Hispanic, NH Black, and NH White groups.

Supplementary income-related inequality analyses used the slope index of inequality (SII) and concentration index (CI) across four ordered household income categories (eTable 2).[30, 31] *Y_i_* denotes prevalence in income group *i*, *w_i_* denotes the corresponding population weight normalized to sum to one, and *R_i_* denotes the ridit score defined as the cumulative population share up to the midpoint of group *i*. SII represents the absolute prevalence difference (percentage points) between highest and lowest income ranks, computed as the weighted slope of *Y_i_* on the centered *R_i_*. CI was computed as 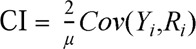, where *μ* is the weighted mean prevalence. Both metrics were reported in percentage points (pp) with 95% UIs derived from posterior draws.

### Patient and public involvement

Patients or the public were not involved in the design, conduct, reporting, or dissemination plans of this research. This study used secondary data from publicly available national surveys (BRFSS and NHANES).

## Results

All results are modeled estimates integrating BRFSS and NHANES data from 1999 through 2023.

### National Trends by Race/Ethnicity and Sex

From 1999 to 2023, age-standardized total hypertension prevalence increased in every race/ethnicity-sex stratum (Table 1; Figure 1; eTable 14). In 1999, total prevalence ranged from 24.4% (95% UI, 22.9%-25.9%) among Hispanic females to 45.4% (95% UI, 43.4%-47.5%) among non-Hispanic Black males. By 2023, these disparities persisted: the highest-burden stratum remained non-Hispanic Black males at 50.4% (95% UI, 48.9%-52.1%), whereas the lowest-burden stratum was Hispanic females at 28.6% (95% UI, 27.4%-29.9%). Across strata, total prevalence increased by 4.08 to 4.99 percentage points during the observed period.

**Figure 1.**
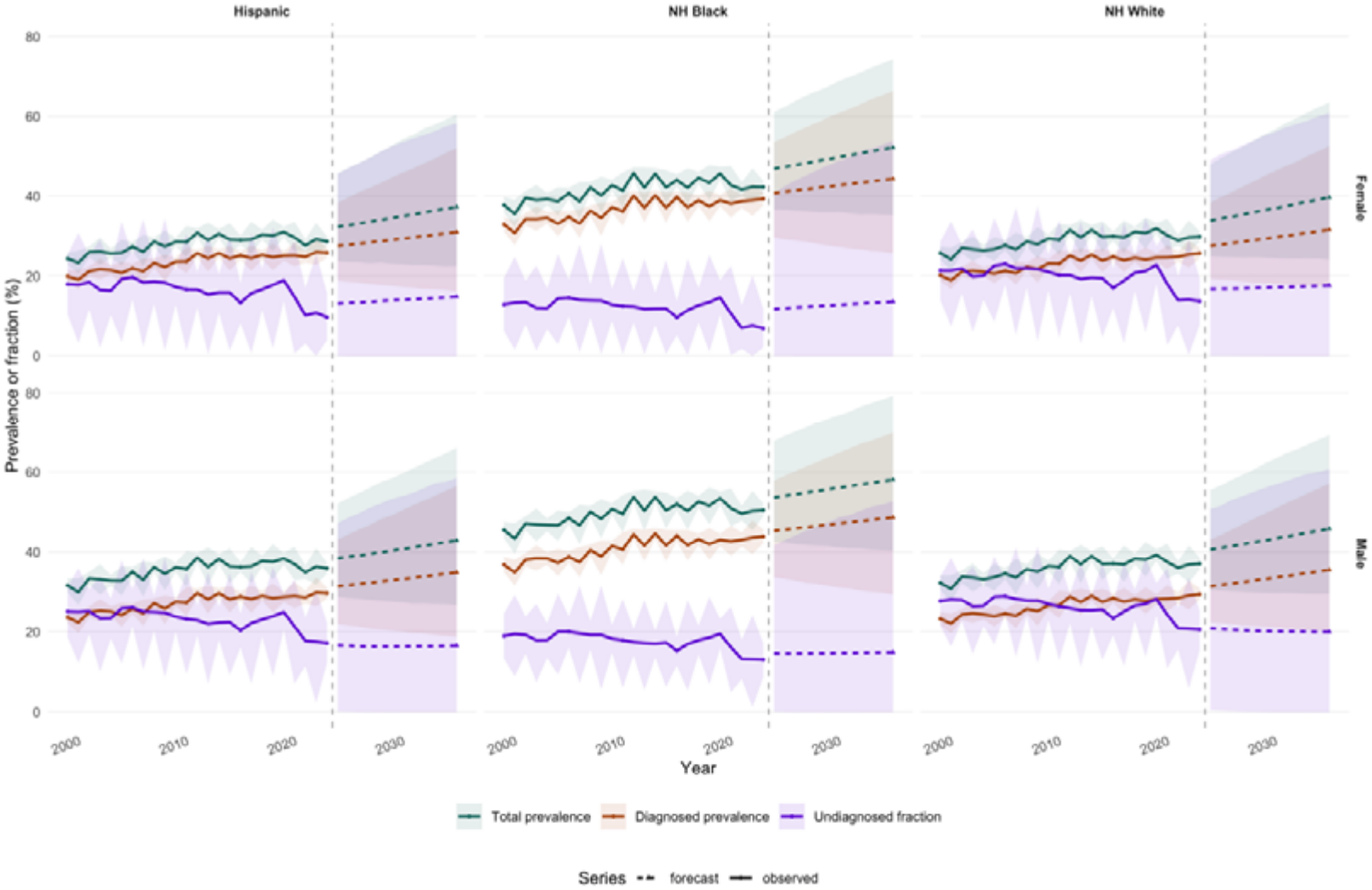
Modeled estimates of age-standardized total and diagnosed hypertension prevalence by race/ethnicity and sex, United States, 1999-2035. Panels are stratified by sex and race/ethnicity. Solid segments indicate observed-period modeled estimates through 2023; dashed segments indicate forecasts from 2024 through 2035.

**Table 1.**
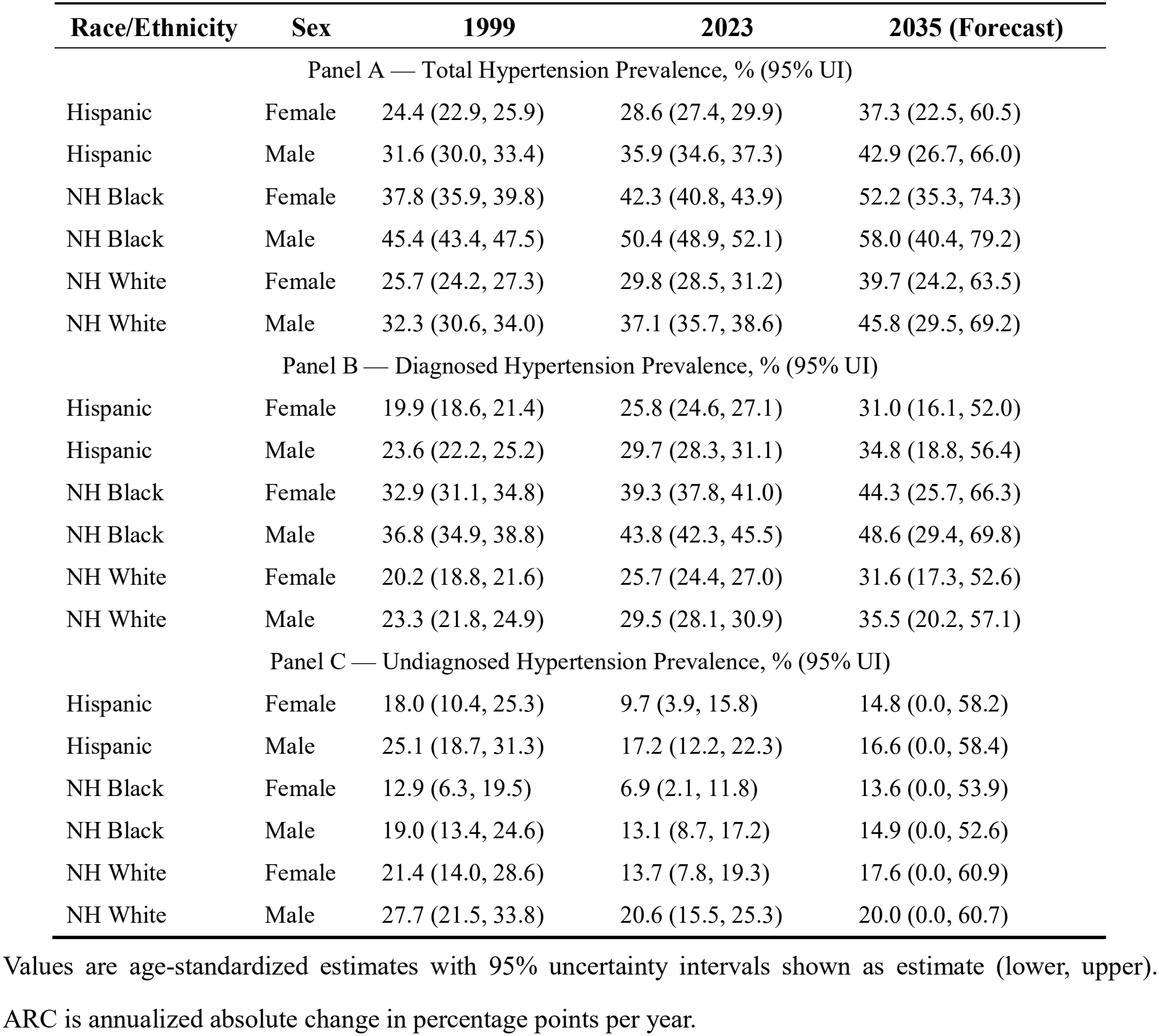
National modeled hypertension burden by race/ethnicity and sex at selected years.

| **Race/Ethnicity** | **Sex** | **1999** | **2023** | **2035 (Forecast)** |
|---|---|---|---|---|
| Panel A — Total Hypertension Prevalence, % (95% UI) |  |  |  |  |
| Hispanic | Female | 24.4 (22.9, 25.9) | 28.6 (27.4, 29.9) | 37.3 (22.5, 60.5) |
| Hispanic | Male | 31.6 (30.0, 33.4) | 35.9 (34.6, 37.3) | 42.9 (26.7, 66.0) |
| NH Black | Female | 37.8 (35.9, 39.8) | 42.3 (40.8, 43.9) | 52.2 (35.3, 74.3) |
| NH Black | Male | 45.4 (43.4, 47.5) | 50.4 (48.9, 52.1) | 58.0 (40.4, 79.2) |
| NH White | Female | 25.7 (24.2, 27.3) | 29.8 (28.5, 31.2) | 39.7 (24.2, 63.5) |
| NH White | Male | 32.3 (30.6, 34.0) | 37.1 (35.7, 38.6) | 45.8 (29.5, 69.2) |
| Panel B — Diagnosed Hypertension Prevalence, % (95% UI) |  |  |  |  |
| Hispanic | Female | 19.9 (18.6, 21.4) | 25.8 (24.6, 27.1) | 31.0 (16.1, 52.0) |
| Hispanic | Male | 23.6 (22.2, 25.2) | 29.7 (28.3, 31.1) | 34.8 (18.8, 56.4) |
| NH Black | Female | 32.9 (31.1, 34.8) | 39.3 (37.8, 41.0) | 44.3 (25.7, 66.3) |
| NH Black | Male | 36.8 (34.9, 38.8) | 43.8 (42.3, 45.5) | 48.6 (29.4, 69.8) |
| NH White | Female | 20.2 (18.8, 21.6) | 25.7 (24.4, 27.0) | 31.6 (17.3, 52.6) |
| NH White | Male | 23.3 (21.8, 24.9) | 29.5 (28.1, 30.9) | 35.5 (20.2, 57.1) |
| Panel C — Undiagnosed Hypertension Prevalence, % (95% UI) |  |  |  |  |
| Hispanic | Female | 18.0 (10.4, 25.3) | 9.7 (3.9, 15.8) | 14.8 (0.0, 58.2) |
| Hispanic | Male | 25.1 (18.7, 31.3) | 17.2 (12.2, 22.3) | 16.6 (0.0, 58.4) |
| NH Black | Female | 12.9 (6.3, 19.5) | 6.9 (2.1, 11.8) | 13.6 (0.0, 53.9) |
| NH Black | Male | 19.0 (13.4, 24.6) | 13.1 (8.7, 17.2) | 14.9 (0.0, 52.6) |
| NH White | Female | 21.4 (14.0, 28.6) | 13.7 (7.8, 19.3) | 17.6 (0.0, 60.9) |
| NH White | Male | 27.7 (21.5, 33.8) | 20.6 (15.5, 25.3) | 20.0 (0.0, 60.7) |

Values are age-standardized estimates with 95% uncertainty intervals shown as estimate (lower, upper). ARC is annualized absolute change in percentage points per year.

Diagnosed hypertension prevalence also increased across all 6 strata. In 2023, diagnosed prevalence ranged from 25.7% (95% UI, 24.4%-27.0%) among non-Hispanic White females to 43.8% (95% UI, 42.3%-45.5%) among non-Hispanic Black males (Table 1; Figure 1). These patterns indicate that rising total burden was not limited to a single demographic subgroup and that the highest levels remained concentrated among non-Hispanic Black adults.

### Undiagnosed Fraction and Diagnostic Coverage

Despite increases in diagnosed prevalence, a substantial share of hypertension remained undiagnosed in every subgroup (Table 1). In 2023, the modeled undiagnosed fraction ranged from 6.9% (95% UI, 2.1%-11.8%) among non-Hispanic Black females to 20.6% (95% UI, 15.5%-25.3%) among non-Hispanic White males. Across all six strata, the undiagnosed fraction was lower in 2023 than in 1999, suggesting improved diagnostic coverage over time but incomplete elimination of detection gaps.

### Model Performance and Internal Diagnostics

Calibration and historical fit diagnostics supported internal consistency of the linked framework (eMethods 2-4; eTable 13; eFigures 2-5). Across race/ethnicity-sex strata, mean out-of-sample root mean square error ranged from 1.83 to 2.17 percentage points for diagnosed hypertension and from 2.90 to 3.30 percentage points for total hypertension, with mean 95% UI coverage ranging from 87.8% to 90.1%.

Prediction error increased in sparser subgroup-year cells and at longer forecast horizons, consistent with wider UIs. These performance characteristics indicate that the historical series represent stabilized model-based estimates rather than simple interpolation of raw survey observations.

### Age and Birth-Cohort Patterns

Hypertension prevalence increased steeply with age, with the highest estimates observed in older adults across all racial and ethnic groups (Figure 2). Birth cohort analyses revealed that, within each income stratum, later-born cohorts developed higher prevalence at comparable ages than earlier cohorts (eFigure 8). Among non-Hispanic White adults with household income <$20,000, for example, the 1980s birth cohort reached 25% prevalence by age 30—five years earlier than the 1970s cohort and ten years earlier than the 1960s cohort. This acceleration was more pronounced at lower income levels.

**Figure 2.**
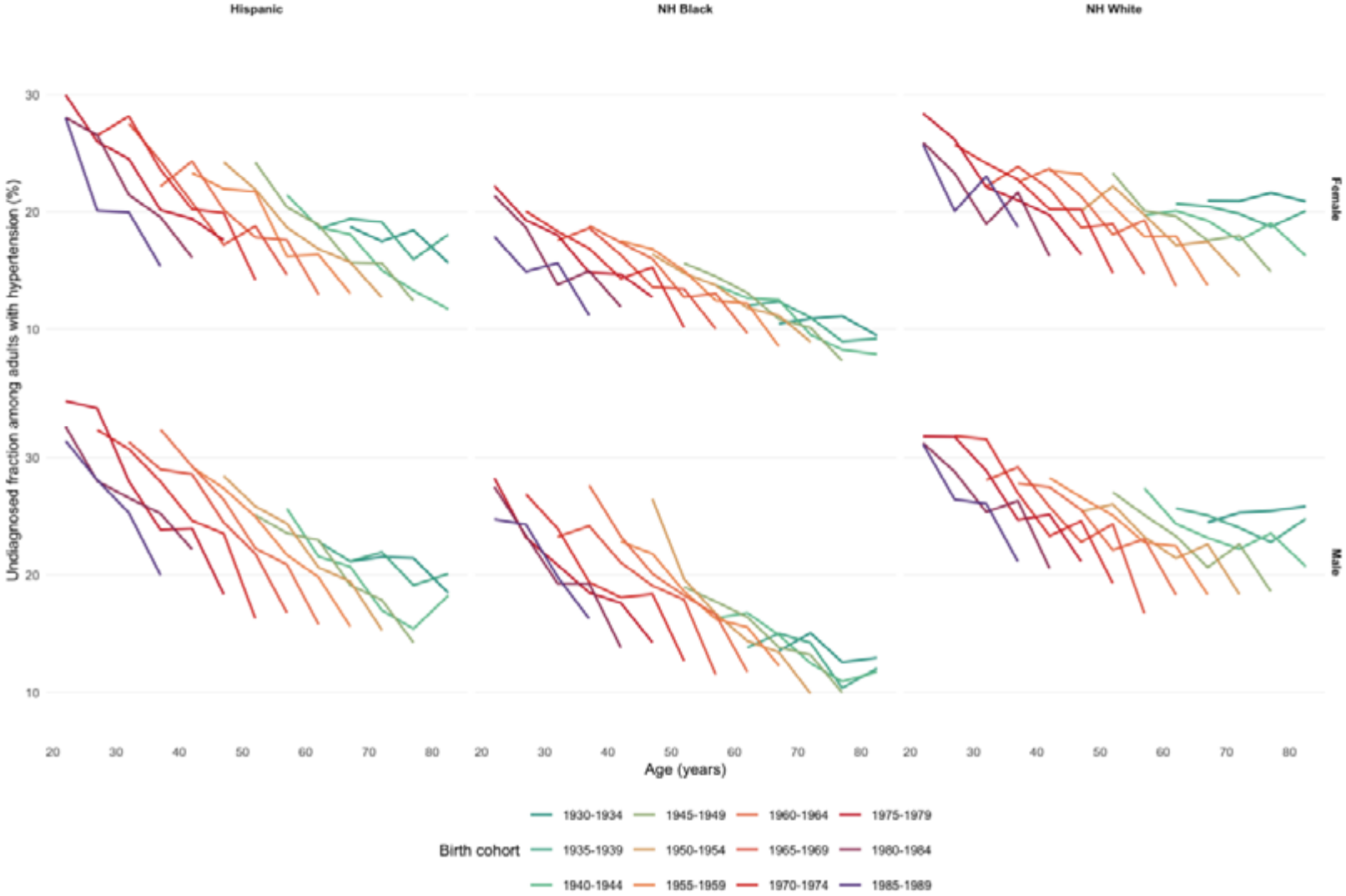
Modeled estimates of total hypertension prevalence across age by birth cohort, United States. Curves summarize age-patterned trajectories across successive birth cohorts; panels are stratified by race/ethnicity and sex.

### State-Level Heterogeneity and Within-State Disparities

State-level estimates revealed substantial geographic heterogeneity in total hypertension prevalence by race and ethnicity (Figure 3). In 2023, the highest burdens were concentrated in the Southern and Appalachian states (the “Hypertension Belt”), particularly Mississippi, Alabama, Louisiana, and West Virginia. This geographic pattern was largely consistent across racial and ethnic groups, although NH Black adults showed modestly higher prevalence than NH White and Hispanic populations. In contrast, the distribution of undiagnosed hypertension showed marked racial/ethnic divergence. Among NH Black adults, the lowest undiagnosed rates were observed in the Upper Midwest, Northeast corridor, and Pacific Coast. Within-state disparities—measured as the range between the highest- and lowest-prevalence race/ethnicity groups—remained substantial in 2023 and were projected to persist through 2035 (Figure 4; eTable 7).

**Figure 3.**
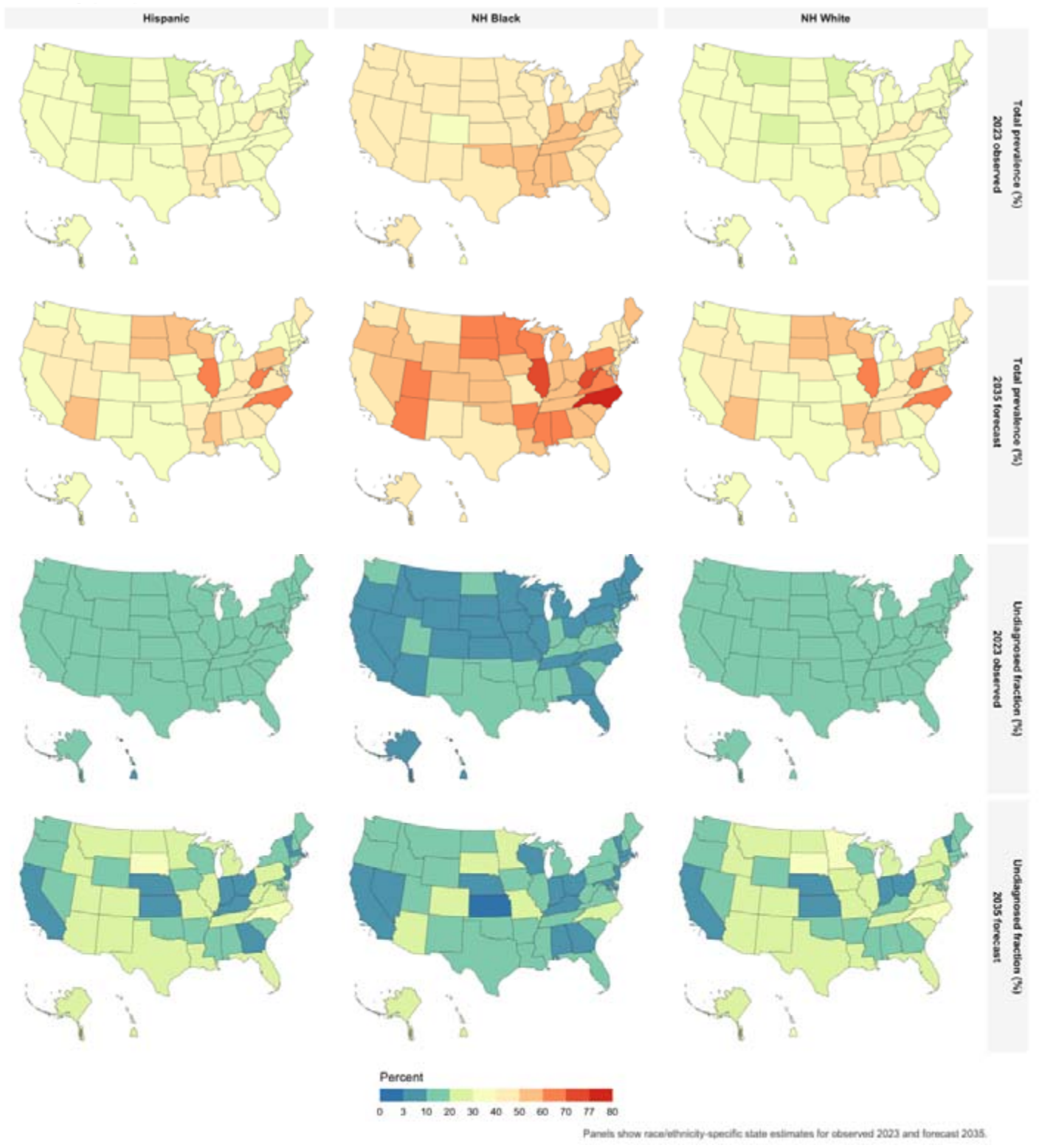
State-level maps of age-standardized total hypertension prevalence by race/ethnicity, United States. Panels summarize modeled state-level burden across race/ethnicity groups for observed and forecast time points.

**Figure 4.**
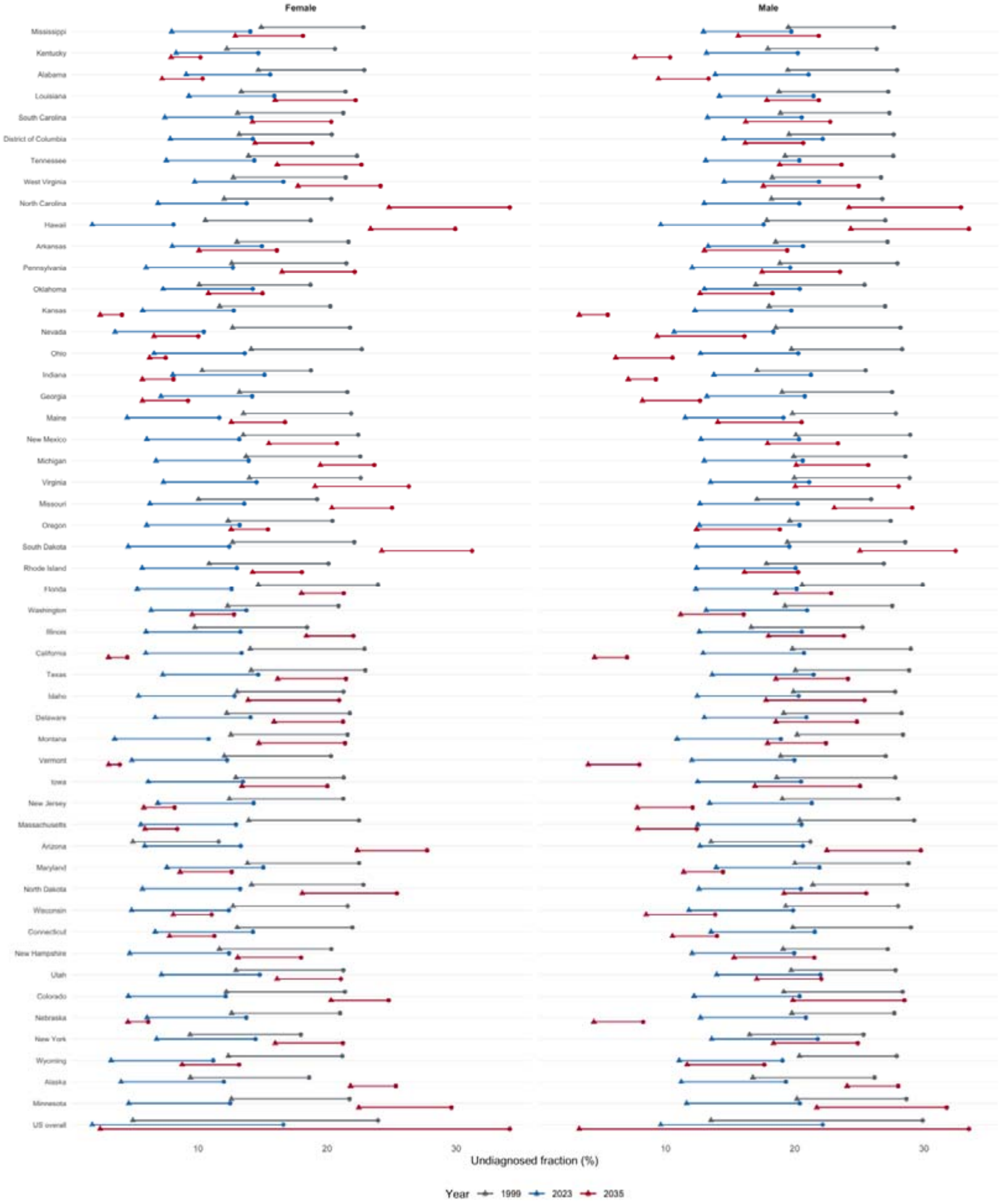
Within-state race/ethnicity disparities in total hypertension prevalence, United States. Endpoints indicate the lowest- and highest-prevalence race/ethnicity groups within each state-year.

### Race/Ethnicity Disparity and Income-Related Inequality

Disparity analyses revealed persistent Black-White gaps in total hypertension prevalence. In 2023, the prevalence difference between non-Hispanic Black and non-Hispanic White adults was 12.45 percentage points (95% UI, 9.60-15.35) for females and 13.34 percentage points (95% UI, 10.30-16.42) for males, with a national aggregate of 12.90 percentage points (95% UI, 9.95-15.89) (eTables 11-12; eFigures 13-17). Income-stratified analyses indicated persistent concentration of hypertension burden in lower-income groups. The SII for total prevalence was −13.68 percentage points (95% UI, −16.63 to −10.73) in 1999 and −14.10 percentage points (95% UI, −16.84 to −11.39) in 2023; the concentration index (CI) remained negative across both years (1999: −0.069 [95% UI, −0.084 to −0.054]; 2023: −0.058 [95% UI, −0.070 to −0.047]) (eTable 10; eFigures 13-14).

### Forecasts Through 2035

Ensemble projections indicated continued growth in total hypertension prevalence through 2035, with substantially wider uncertainty intervals at longer horizons (Table 1; Figure 1; eTable 14). Among non-Hispanic Black adults, for example, projected total prevalence in 2035 was 52.2% (95% UI, 35.3%-74.3%) for females and 58.0% (95% UI, 40.4%-79.2%) for males. These forecasts suggest burden will continue rising, but widening uncertainty intervals underscore that long-term projections represent model-based scenarios—conditional on recent dynamics persisting—rather than deterministic predictions.

### Exploratory Medicaid Expansion Analysis

Exploratory analyses comparing Medicaid expansion states with non-expansion states (difference-in-differences with two-way fixed effects) suggested that expansion was associated with a modest increase in the undiagnosed fraction: 0.35 percentage points (95% CI, 0.07-0.64) across all income groups and 0.46 percentage points (95% CI, 0.04-0.88) in the lowest income category (eTable 8). Given the observational design and potential unmeasured confounding, these associations should not be interpreted as causal.

## Discussion

From 1999 to 2023, age-standardized hypertension prevalence increased across all U.S. population groups, with persistent and widening disparities by income, race/ethnicity, sex, and geography. Notably, non-Hispanic Black males consistently exhibited the highest disease burden, while Hispanic females maintained the lowest. Diverging from national health equity objectives, the absolute Black-White disparity expanded, reaching 12.90 percentage points by 2023. Although diagnostic coverage improved, substantial undiagnosed hypertension persisted across all subgroups (6.9%–20.6%). Ensemble forecasts suggest continued increases through 2035, with prevalence exceeding 50% among non-Hispanic Black adults (52.2% in females and 58.0% in males), indicating that without structural interventions, inequities are likely to further widen.

Despite decades of risk-factor modification, the relative Black–White disparity in hypertension has remained stubbornly persistent.[32] Evidence indicates that neighborhood deprivation, chronic stress, and unequal access to care contribute substantially to observed inequities.[9, 33, 34] Income-stratified analyses support this interpretation, with a persistently negative SII (−14.10 percentage points in 2023), indicating convergence of low-income populations toward historically high-risk levels.

Substantial undiagnosed hypertension remains a key barrier to effective control. The undiagnosed fraction ranged from 6.9% to 20.6%, with particularly high levels among non-Hispanic White males, consistent with a potential “low-risk perception” effect that may reduce clinical suspicion and screening intensity.[35] Conversely, Medicaid expansion under the ACA was associated with a modest increase in undiagnosed fractions (+0.35 percentage points across all incomes; +0.46 in the lowest income group), likely reflecting a transient detection effect: expanded coverage brought previously undetected individuals into clinical surveillance, temporarily increasing the undiagnosed pool as screening outpaced formal diagnostic confirmation.[36–38] More broadly, diagnostic gaps reflect both individual-level barriers (health literacy, risk perception, and healthcare distrust) and system-level constraints, including limited primary care access, cost barriers, and fragmented care pathways.[39] Delayed diagnosis increases long-term cardiovascular risk and contributes to substantially higher downstream healthcare costs.[40, 41]

Our findings also highlight divergent temporal patterns in U.S. hypertension trends.CDC surveillance data suggest a U-shaped pattern—declining from 47.0% in 1999-2000 to 41.7% in 2013–2014 before rebounding to 45.4% by 2017-2018 and 47.7% by 2021-2023.[42, 43] In contrast, our modeled estimates reveal a monotonic upward trend across all strata from 1999 to 2023. Notably, both analytical systems converge on the critical post-2013 inflection point: the recent rebound and 6.0 percentage-point surge over the past decade strongly align with our projections of continued escalation through 2035. Strikingly, whether characterized as U-shaped resurgence or secular increase, this US-specific trajectory contrasts sharply with global trends. Global analyses demonstrate that hypertension prevalence declined by 2.6% in high-income countries between 2000 and 2010, attributable to improved awareness.[39] This divergence suggests that whereas comparable wealthy nations achieved measurable prevention gains, the United States experienced a secular trend reversal.

Long-term, state-level forecasts of hypertension burden remain scarce in the extant literature, an evidence gap our ensemble forecasts through 2035 seek to address. Our results suggest that without targeted structural interventions addressing the “Hypertension Belt” and persistent within-state racial inequities, prevalence among non-Hispanic Black adults will climb to 58.0% for males and 52.2% for females by 2035. These projections are consistent with prior cardiovascular forecasts, including estimates of 61.0% prevalence by 2050 and a 27.2% increase by 2060, with disproportionate burdens among Black and Hispanic populations.[44, 45] Although such macro-level simulations lack state-level granularity, they lend credibility to these concerning scenarios.

Prior national studies have documented racial and ethnic disparities and income-related inequalities in hypertension.[5, 6, 8] However, most rely on either survey-based self-reported diagnosis or biomarker-based estimates in isolation. By integrating NHANES and BRFSS data, our study provides a unified framework to jointly estimate total prevalence, diagnosed prevalence, and undiagnosed burden at the state level over time. The NHANES-to-BRFSS calibration approach offers a scalable framework for health equity surveillance in contexts where nationally measured biomarker data are available, but state-representative examination data are unavailable.

These results have important policy implications. Total prevalence reflects underlying population disease burden, diagnosed prevalence captures health system engagement, and the undiagnosed fraction identifies critical gaps in early detection. The “Hypertension Belt”—encompassing Mississippi, Alabama, Louisiana, West Virginia, Arkansas, and Oklahoma—urgently requires state-specific dual strategies combining primary prevention with intensified detection. In Mississippi and West Virginia, where prevalence is among the nation’s highest and Black–White disparities exceed the national average, state health departments should deploy community health worker programmes adapted to rural Delta and Appalachian contexts, with dedicated funding for blood-pressure screening in pharmacies, faith-based organizations, and rural cooperative extension centres. In Louisiana and Alabama, which face both high prevalence and rural hospital closures, Medicaid Section 1115 waivers should reimburse mobile diagnostic units and telemedicine screening, translating coverage access into accessible point-of-care diagnosis rather than passive enrolment. Critically, while the Affordable Care Act has expanded coverage, our findings suggest that “access to coverage” does not equate to “effective healthcare”: Medicaid-expansion states showed a transient 0.35–0.46 percentage-point rise in undiagnosed fractions, indicating that newly insured individuals entered care without immediate hypertension detection. To close this gap, CMS should incorporate hypertension screening into Medicaid managed-care quality metrics, while states with limited safety-net capacity—such as Mississippi, Alabama, and Georgia—should leverage federally qualified health centres to deliver free screening for uninsured adults. For non-Hispanic White males, who exhibited the highest undiagnosed fraction (20.6%), workplace wellness requirements in manufacturing and extraction-industry states (e.g., West Virginia, Kentucky, Oklahoma) should integrate annual blood-pressure screening into occupational health protocols. At the federal level, the concentration of hypertension in lower-income groups (SII −14.10 percentage points) demands upstream structural interventions: FDA sodium-reduction targets for processed foods, USDA incentives for fruits and vegetables in the Supplemental Nutrition Assistance Programme, and CDC-funded smoke-free policies in high-tobacco-burden southeastern states. Without such integrated, state-tailored strategies, projected prevalence exceeding 50% among non-Hispanic Black adults by 2035 will deepen geographic and racial cardiovascular inequities.

This study has several strengths, including integration of complementary surveillance systems, a transparent calibration framework, and the propagation of uncertainty across all major estimation stages. The analysis provides extensive historical coverage and detailed technical reporting (Supplement 1) alongside machine-readable outputs to facilitate reproducibility. Limitations should also be considered. First, BRFSS hypertension outcomes are self-reported and may be subject to recall or reporting bias. Second, to maintain stable state-year estimates, the primary analysis was restricted to three major racial and ethnic groups. Third, the absence of observed BRFSS data in select years and heterogeneities in state participation necessitated model-based borrowing of information across temporal and spatial dimensions. Finally, while our projections provide critical foresight, forecast uncertainty widens markedly as the model approached the 2035 horizon.

In conclusion, hypertension prevalence in the United States increased from 1999 to 2023 and is projected to continue rising through 2035, accompanied by persistent and widening racial, socioeconomic, and geographic disparities. An integrated NHANES-BRFSS framework enables simultaneous assessment of recognized burden, underlying burden, and detection gaps at the state level. These findings highlight the need for coordinated strategies that combine prevention, improved detection, and equitable care delivery to reduce the future burden of hypertension in the US.

## Declarations

### Ethics approval

We conducted this study in accordance with the Declaration of Helsinki. NHANES protocols were reviewed and approved by the National Center for Health Statistics Ethics Review Board, and BRFSS was conducted under CDC institutional oversight.

### Consent for publication

Not applicable.

### Clinical trial number

Not applicable.

## Acknowledgments

We thank all the participants and researchers from the BRFSS and NHANES. We also extend our thanks to all the participants involved in this study.

## Author Contributions

C.L. and F.H. wrote the first draft of the manuscript. F.H. designed and conceptualized the study. F.H. and C.L. contributed to data analysis. All authors approved the final version of the manuscript. C.L. and F.H. contributed equally to the work.

## Data availability

Deidentified participant data, along with the data dictionary defining each field, will be available from the corresponding author.

