## Supplemental methods, tables and figures for "State-Level Hypertension Burden and Undiagnosed Fraction in the United States: Racial Disparities and Geographic Variation, 1999-2023"

**Supplementary Online Content**

**Contents**

- eMethods
  - Overview of analytic framework
  - Statistical race and ethnicity groups
  - Input data processing
  - Calibration model (NHANES to BRFSS)
  - Spatiotemporal smoothing model
  - Forecasting model
  - Income-related inequality metrics
  - Population weighting for aggregation
  - Optional medicaid expansion analysis
  - General statistical methods
- eTable 1. GATHER checklist
- eTable 2. Income harmonization crosswalk
- eTable 3. BRFSS year availability for diagnosed hypertension outcome
- eTable 3B. BRFSS state coverage by year
- eTable 4. Study characteristics
- eTable 5. Data sources
- eTable 6. Model validation by subgroup (machine-readable)
- eTable 7. Full state-level estimates (machine-readable)
- eTable 8. Medicaid DID full results (machine-readable)
- eTable 9. Medicaid event-study coefficients (machine-readable)
- eTable 10. National income-related inequality metrics
- eTable 11. Race/ethnicity disparity metrics by sex
- eTable 12. National race/ethnicity disparity metrics
- eTable 13. Forecast validation performance by race/ethnicity and sex
- eTable 14. Changes in total and diagnosed prevalence, and undiagnosed fraction
- eFigures 1-17
- eReferences

eMethods

Overview of analytic framework

The Study A analysis proceeded in 6 linked stages: (1) cleaning and harmonization of BRFSS and NHANES inputs; (2) NHANES-based calibration to estimate the probability of diagnosis among adults with total hypertension; (3) application of calibration draws to BRFSS diagnosed prevalence estimates; (4) Bayesian spatiotemporal smoothing to generate complete annual state-level series; (5) age standardization and uncertainty propagation; and (6) ensemble forecasting through 2035. eFigure 1 illustrates the overall framework.

Historical calibration and spatiotemporal estimation propagated 1000 posterior draws. Forecasting used 500 draws for computational efficiency. Uncertainty intervals (UIs) were defined as the 2.5th and 97.5th percentiles of draw distributions.

Statistical race and ethnicity groups

Race and ethnicity were defined from self-identified survey responses. Primary analyses report Hispanic (any race), non-Hispanic Black, and non-Hispanic White groups, which provided the most stable coverage across years, states, and demographic strata in BRFSS and NHANES. These groups were selected to balance interpretability, consistency with prior hypertension surveillance literature, and stability of state-year estimates.

Data sources and availability

All primary inputs were public-use deidentified microdata. BRFSS annual public-use survey files were obtained from the US Centers for Disease Control and Prevention.

NHANES public-use microdata were obtained from the National Center for Health Statistics. Supporting inputs for age standardization, mapping, and optional policy analyses are summarized in eTable 5.

The analysis produced derived intermediate products, posterior summaries, and publication outputs included in the Study A writing package. Machine-readable tables are provided where output scale exceeds practical narrative display.

eMethods 1. Input data processing

*BRFSS*

Annual BRFSS public-use microdata files for survey years 1999-2023 were processed to retain adults aged 20 years or older.2 Diagnosed hypertension was defined using BRFSS BPHIGH* (“Ever told you have high blood pressure?”). Complex survey design features, including weights, strata, and primary sampling units, were retained for all direct estimation steps.

Race and ethnicity were harmonized to 3 mutually exclusive groups: Hispanic (any race), non-Hispanic Black, and non-Hispanic White. Household income was recorded using INCOME2 (1999-2020) and INCOME3 (2021-2023), then mapped to 4 harmonized categories (<$20,000; $20,000-$34,999; $35,000-$74,999; >$75,000) using the crosswalk in eTable 2. Age was grouped into 5-year intervals (20-24, 25-29, …, 80+).

BRFSS state coverage varied across years (eTable 3B). For years and states without observed diagnosed hypertension outcomes, estimates were obtained through the spatiotemporal model using borrowing across time and geography.

*NHANES*

NHANES microdata from 1999-2023 were processed to retain adults aged 20 years or older and to construct measured blood pressure and medication indicators. Total hypertension was defined as mean systolic blood pressure of at least 140 mm Hg, mean diastolic blood pressure of at least 90 mm Hg, or current antihypertensive medication use. Diagnosed hypertension was defined as self-reported clinician diagnosis. The undiagnosed fraction was defined among those meeting total hypertension criteria but reporting no prior diagnosis.

Because NHANES blood pressure measurement protocols changed beginning in 2017-2018, oscillometric measurements were calibrated to an auscultatory-equivalent scale using protocol-bridging adjustments derived from paired measurement information where available (eFigure 12).

eMethods 2. Calibration model (NHANES to BRFSS)

We estimated the probability of diagnosis among adults with total hypertension in NHANES using a binomial model implemented with INLA. For stratum j, diagnosed cases were modeled conditional on the number of adults meeting total hypertension criteria.

$$\text{D}_{\text{j}}\text{∼Binomial(}\text{T}_{\text{j}}\text{,}\text{π}_{\text{j}}\text{)}$$

$$\text{logit(}\text{π}_{\text{j}}\text{)=}\text{β}_{\text{0}}\text{+}\text{β}_{\text{1}}\text{sex}_{\text{j}}\text{+}\text{β}_{\text{2}}\text{race}_{\text{j}}\text{+}\text{β}_{\text{3}}\text{income}_{\text{j}}\text{+}\text{β}_{\text{4}}\text{education}_{\text{j}}\text{+}\text{β}_{\text{5}}\text{BMI}_{\text{j}}\text{+}\text{β}_{\text{6}}\text{year}_{\text{j}}\text{+}\text{f}_{\text{age}}\text{(}\text{age}_{\text{j}}\text{)+}\text{u}_{\text{race×income,j}}\text{+}\text{u}_{\text{year×income,j}}$$

Random effects were specified as: - $\text{f}_{\text{age}}\text{(⋅)}$: second-order random walk (RW2) with PC prior $\text{σ=(1,0.01)}$ - $\text{u}_{\text{race×income}}$: IID random effect with PC prior $\text{σ=(1,0.01)}$ - $\text{u}_{\text{year×income}}$: IID random effect with PC prior $\text{σ=(1,0.01)}$

The linear predictor included sex, race/ethnicity, income category, education, body mass index category, and centered calendar time, with additional random effects to capture smooth age structure and joint heterogeneity across demographic cells. Posterior samples were generated using inla.posterior.sample() and propagated through downstream estimation.

For each BRFSS state × year × race/ethnicity × sex × income × age cell, diagnosed prevalence was estimated using complex-survey methods. Total hypertension prevalence was then derived at the draw level as diagnosed prevalence divided by calibrated P(diagnosed | total hypertension), enforcing the logical constraint that total prevalence must be at least diagnosed prevalence. Undiagnosed prevalence and the undiagnosed fraction were derived deterministically from total and diagnosed components.

eMethods 3. Spatiotemporal smoothing model

To generate spatially coherent annual estimates for all 51 jurisdictions (50 states and the District of Columbia), we fit Bayesian hierarchical spatiotemporal binomial models using INLA with a BYM2 spatial structure over states. The modeling framework included demographic fixed effects and temporal components to preserve annual adjacency while stabilizing sparse subgroup-state cells. A complete annual grid from 1999 to 2023 was used to prevent time compression in years when BRFSS diagnosed hypertension was unavailable. In the primary analytic series, BRFSS outcomes were unavailable in 2006, 2008, 2010, 2012, 2014, 2016, 2018, 2020, and 2022; these subgroup-years were treated as prediction rows. Variable state participation in selected observed years was likewise accommodated through the hierarchical model.

State-demographic cell prevalence was estimated with Bayesian spatiotemporal models. For state (s), race/ethnicity group (r), sex (g), age group (a), income category (i), and year (t):

$$\text{Y}_{\text{srgait}}\text{∼Binomial(}\text{N}_{\text{srgait}}\text{,}\text{p}_{\text{srgait}}\text{)}$$

$$\text{logit(}\text{p}_{\text{srgait}}\text{)=}\text{β}_{\text{0}}\text{+}\text{β}_{\text{1}}\text{race}_{\text{r}}\text{+}\text{β}_{\text{2}}\text{sex}_{\text{g}}\text{+}\text{β}_{\text{3}}\text{income}_{\text{i}}\text{+}\text{β}_{\text{4}}\text{year}_{\text{t}}\text{+}\text{β}_{\text{5}}\text{(}\text{race}_{\text{r}}\text{×}\text{income}_{\text{i}}\text{)+}\text{f}_{\text{age}}\text{(a)+}\text{f}_{\text{state}}\text{(s)+}\text{f}_{\text{year}}\text{(t)+}\text{u}_{\text{state×year}}\text{(s,t)+}\text{u}_{\text{state×income}}\text{(s,i)}$$

Random effects included: - $\text{f}_{\text{age}}\text{(⋅)}$: RW2 smoothing with PC prior $\text{σ=(1,0.01)}$ - $\text{f}_{\text{state}}\text{(⋅)}$: BYM2 spatial model (Besag-York-Mollie) with US adjacency graph, PC prior $\text{σ=(1,0.01)}$ and $\text{ϕ=(0.5,0.5)}$ - $\text{f}_{\text{year}}\text{(⋅)}$: RW1 temporal smoothing with PC prior $\text{σ=(1,0.01)}$ - $\text{u}_{\text{state×year}}$: IID interaction (Type I) with PC prior $\text{σ=(1,0.01)}$ - $\text{u}_{\text{state×income}}$: IID interaction to allow varying income gradients by state, PC prior $\text{σ=(1,0.01)}$

This stabilized sparse cells and propagated uncertainty through posterior sampling.

eMethods 4. Forecasting model

We forecasted total and diagnosed hypertension prevalence through 2035 using a generalized ensemble of 12 submodels.

• 6 annualized rate-of-change models (arc_*)

• 6 spline-based meta-regression models (mrbrt_*), implemented as weighted spline regressions

Each model class was evaluated under alternative recency weights. Candidate submodels were trained on 1999-2012 data and evaluated on 2013-2023 holdout years. Ensemble weights were assigned using inverse validation RMSE. eFigures 2 through 5 summarize holdout performance and ensemble behavior across outcomes and subgroup structures.

eMethods 5. Income-related inequality metrics (SII and CI)

Income-related inequality metrics were computed over the 4 ordered income categories using population weights. Let y_i_ be prevalence in income group i, w_i_ the corresponding population weight normalized to sum to one, and R_i_ the ridit score defined as the cumulative population share up to the midpoint of each income group.

• SII was computed as the weighted slope of y_i_ on the centered ridit score, scaled to represent the absolute prevalence difference (percentage points) between the highest and lowest income ranks.

• CI was computed as 2 × cov(y, R) / , where is the weighted mean prevalence.

eMethods 6. Population weighting for aggregation

Observed-year national aggregation used BRFSS design-weight sums by demographic cell. For forecast years, the most recent observed weights were carried forward to preserve

comparability in national summaries over time. This approach aligns the state-level modeled series with the national summaries presented in Table 1 and Supplement 1.

eMethods 7. Optional medicaid expansion analysis

An exploratory policy module evaluated associations between Medicaid expansion under the Affordable Care Act and hypertension outcomes using two-way fixed-effects difference-in-differences and event-study specifications, with state and year fixed effects and standard errors clustered by state. Results are summarized in eTables 8-9 and eFigures 7 and 11.

eMethods 8. General statistical methods

Uncertainty was propagated through calibration, spatiotemporal smoothing, and forecasting. Point estimates are reported as draw means, and 95% uncertainty intervals are the 2.5th and 97.5th percentiles of the draw distributions. Forecast validation used a fixed temporal split: 1999-2012 for model fitting and 2013-2023 for validation. For secondary policy models, 95% CIs were obtained from regression-based inference with state-clustered standard errors.

eTables

eTable 1. GATHER checklist

| **Item** | **Check item** | **Reporting location** |
| --- | --- | --- |
| 1 | Define indicators, populations, age/sex groups, locations, and time period for estimates. | Manuscript Abstract; Methods (Study Design and Data Sources, Outcome Definitions) |
| 2 | List funding sources. | Manuscript Article Information (Funding/Support) |
| 3 | Describe how input data were identified and accessed. | Manuscript Methods (Study Design and Data Sources); eTable 5 |
| 4 | Specify inclusion/exclusion criteria and ad hoc exclusions. | eMethods 1 |
| 5 | Provide key characteristics for each included data source. | eTables 3, 3B, 4, and 5 |
| 6 | Describe potentially important input-data biases. | Manuscript Discussion (Strengths and Limitations); eMethods 1-2 |
| 7 | Describe and source additional non-synthesized inputs. | eMethods 6-8; eTable 5 |
| 8 | Provide data inputs in extractable format or explain access constraints. | eTables 2-13; Manuscript Data Sharing Statement |
| 9 | Provide a conceptual overview of analysis methods. | Manuscript Methods (Statistical Framework); eFigure 1 |
| 10 | Describe analysis steps in detail, including preprocessing, adjustments, and models. | Manuscript Methods; eMethods 1-8 |
| 11 | Describe candidate model evaluation and final model selection. | eMethods 4; eFigures 2-5; eTable 13 |
| 12 | Report model performance and sensitivity analyses. | Manuscript Results; eTable 6; eTable 13; eFigures 2-5 |
| 13 | Describe uncertainty calculation and sources included/excluded. | Manuscript Methods (Disparity Metrics, Secondary Analyses, and Reporting); eMethods 8 |
| 14 | State how analytic/statistical code can be accessed. | Manuscript Data Sharing Statement |
| 15 | Provide published estimates in extractable format. | eTable 7 |
| 16 | Report quantitative uncertainty for estimates. | Manuscript Table 1 and Results; eTables 10-13 |
| 17 | Interpret findings in context of existing evidence and explain differences from prior work. | Manuscript Discussion |
| 18 | Discuss limitations, including model assumptions and data constraints. | Manuscript Discussion (Strengths and Limitations) |

eTable 2. Harmonized income-category crosswalk for BRFSS source variables

| **Source variable** | **Source code** | **Source label** | **Harmonized income group** | **Harmonized label** | **Year range** |
| --- | --- | --- | --- | --- | --- |
| INCOME2 | 1 | <$10,000 | 1 | <$20,000 | 1999-2020 |
| INCOME2 | 2 | $10,000-$14,999 | 1 | <$20,000 | 1999-2020 |
| INCOME2 | 3 | $15,000-$19,999 | 1 | <$20,000 | 1999-2020 |
| INCOME2 | 4 | $20,000-$24,999 | 2 | $20,000-$34,999 | 1999-2020 |
| INCOME2 | 5 | $25,000-$34,999 | 2 | $20,000-$34,999 | 1999-2020 |
| INCOME2 | 6 | $35,000-$49,999 | 3 | $35,000-$74,999 | 1999-2020 |
| INCOME2 | 7 | $50,000-$74,999 | 3 | $35,000-$74,999 | 1999-2020 |
| INCOME2 | 8 | ≥$75,000 | 4 | ≥$75,000 | 1999-2020 |
| INCOME3 | 1 | <$10,000 | 1 | <$20,000 | 2021-2023 |
| INCOME3 | 2 | $10,000-$14,999 | 1 | <$20,000 | 2021-2023 |
| INCOME3 | 3 | $15,000-$19,999 | 1 | <$20,000 | 2021-2023 |
| INCOME3 | 4 | $20,000-$24,999 | 2 | $20,000-$34,999 | 2021-2023 |
| INCOME3 | 5 | $25,000-$34,999 | 2 | $20,000-$34,999 | 2021-2023 |
| INCOME3 | 6 | $35,000-$49,999 | 3 | $35,000-$74,999 | 2021-2023 |
| INCOME3 | 7 | $50,000-$74,999 | 3 | $35,000-$74,999 | 2021-2023 |
| INCOME3 | 8 | $75,000-$99,999 | 4 | ≥$75,000 | 2021-2023 |
| INCOME3 | 9 | $100,000-$149,999 | 4 | ≥$75,000 | 2021-2023 |
| INCOME3 | 10 | $150,000-$199,999 | 4 | ≥$75,000 | 2021-2023 |
| INCOME3 | 11 | ≥$200,000 | 4 | ≥$75,000 | 2021-2023 |

This crosswalk maps BRFSS INCOME2 and INCOME3 responses into 4 harmonized income groups used for inequality analyses and policy extensions.

eTable 3. BRFSS year availability for diagnosed hypertension outcome

| **Year** | **N** | **Htn** | **Prev Raw** | **Pct Income Missing** | **Pct Race Missing** | **Pct Design Missing** |
| --- | --- | --- | --- | --- | --- | --- |
| 1999 | 150352 | 38752 | 25.77 | 14.95 | 0.43 | 0 |
| 2000 | 17794 | 4857 | 27.3 | 14.06 | 0.51 | 0 |
| 2001 | 196660 | 53834 | 27.37 | 14.24 | 0.32 | 0 |
| 2002 | 37344 | 11394 | 30.51 | 11.96 | 0.51 | 0 |
| 2003 | 248416 | 73739 | 29.68 | 12.76 | 0.36 | 0 |
| 2004 | 48769 | 16468 | 33.77 | 12.76 | 0.4 | 0 |
| 2005 | 339102 | 109562 | 32.31 | 13.08 | 0.42 | 0 |
| 2006 | 0 | 0 | NA | NA | NA | NA |
| 2007 | 411175 | 149411 | 36.34 | 13.06 | 0.42 | 0 |
| 2008 | 0 | 0 | NA | NA | NA | NA |
| 2009 | 412886 | 163476 | 39.59 | 12.85 | 0.49 | 0 |
| 2010 | 0 | 0 | NA | NA | NA | NA |
| 2011 | 482472 | 195717 | 40.57 | 13.76 | 0 | 0 |
| 2012 | 0 | 0 | NA | NA | NA | NA |
| 2013 | 472053 | 194927 | 41.29 | 14.13 | 1.73 | 0 |
| 2014 | 0 | 0 | NA | NA | NA | NA |
| 2015 | 423476 | 174594 | 41.23 | 17.65 | 1.68 | 0 |
| 2016 | 0 | 0 | NA | NA | NA | NA |
| 2017 | 432517 | 177843 | 41.12 | 16.32 | 1.96 | 0 |
| 2018 | 0 | 0 | NA | NA | NA | NA |
| 2019 | 398701 | 165590 | 41.53 | 18.74 | 2.14 | 0 |
| 2020 | 0 | 0 | NA | NA | NA | NA |
| 2021 | 419728 | 168760 | 40.21 | 21.07 | 2.48 | 0 |
| 2022 | 0 | 0 | NA | NA | NA | NA |
| 2023 | 413327 | 172021 | 41.62 | 19.57 | 2.19 | 0 |

This table documents observed BRFSS sample counts, hypertension cases, and availability patterns across survey years.

eTable 3B. BRFSS state coverage by year

| **Year** | **No.states** |
| --- | --- |
| 1999 | 51 |
| 2000 | 6 |
| 2001 | 51 |
| 2002 | 11 |
| 2003 | 51 |
| 2004 | 9 |
| 2005 | 51 |
| 2006 | 0 |
| 2007 | 51 |
| 2008 | 0 |
| 2009 | 51 |
| 2010 | 0 |
| 2011 | 51 |
| 2012 | 0 |
| 2013 | 51 |
| 2014 | 0 |
| 2015 | 51 |
| 2016 | 0 |
| 2017 | 51 |
| 2018 | 0 |
| 2019 | 50 |
| 2020 | 0 |
| 2021 | 50 |
| 2022 | 0 |
| 2023 | 49 |

eTable 4. Study characteristics for NHANES and BRFSS analytic inputs

| **Dataset** | **Years** | **N Periods** | **N Total** | **N Hypertension** | **Diagnosed Prev Raw Pct** | **Total Prev Raw Pct** | **Income Missing Pct Mean** | **Race Missing Pct Mean** | **Design Missing Pct Mean** |
| --- | --- | --- | --- | --- | --- | --- | --- | --- | --- |
| NHANES | 1999-2023 | 11 | 61741 | NA | 35.3572177321391 | 46.75022400025916 | 7.183636363636364 | 0 | NA |
| BRFSS | 1999-2023 | 25 | 4904772 | 1870945 | 38.145465646517316 | NA | 15.06 | 1.0025 | 0 |

This table summarizes participant counts, analytic years, and descriptive completeness of the two input data systems.

eTable 5. Data sources

| **Data Source** | **Primary Use** | **Year Coverage** | **Access Type** | **File or Module** |
| --- | --- | --- | --- | --- |
| BRFSS public microdata | Diagnosed hypertension direct estimation and population weighting | 1999-2023 | Public | data/raw/brfss; code/01_clean/01_clean_brfss.R |
| NHANES public microdata | Total hypertension definition and calibration target | 1999-2023 | Public | data/raw/nhanes; code/01_clean/02_clean_nhanes.R |
| GBD 2021 standard population | Age standardization weights | Reference | Public | data/raw/gbd/gbd_2021_standard_population_weights.csv |
| Medicaid expansion policy tracker | Treatment-state assignment and event time for TWFE DID and staggered event-study | 2014-2024 | Public | data/raw/covariates/medicaid_expansion.csv; code/07_policy/01_medicaid_did.R |
| US Census state shapefile | State geometry for map outputs | 2023 | Public | data/shapefiles/cb_2023_us_state_20m.shp |
| State adjacency graph | Spatial neighborhood for BYM2 model | Reference | Derived | data/shapefiles/us_state_adj.graph |

This inventory lists all primary public-use data systems and auxiliary sources used for standardization, mapping, and optional policy analyses.

eTable 6. Model validation by group

| **State Fips** | **Race/ethnicity** | **Sex** | **Income category** | **Outcome** | **No. validation cells** | **Rmse, pp** | **Mae, pp** |
| --- | --- | --- | --- | --- | --- | --- | --- |
| 1 | Hispanic | Female | 1 | diagnosed_prev_as_mean | 6 | 1.003181690245339 | 0.8898428077747709 |
| 1 | Hispanic | Female | 1 | total_prev_as_mean | 6 | 1.467635430345336 | 1.118145160092566 |
| 1 | Hispanic | Female | 2 | diagnosed_prev_as_mean | 6 | 0.9837256115472269 | 0.8793333609500411 |
| 1 | Hispanic | Female | 2 | total_prev_as_mean | 6 | 1.393743272310262 | 1.0595293812941549 |
| 1 | Hispanic | Female | 3 | diagnosed_prev_as_mean | 6 | 0.980950362562022 | 0.8783883000171759 |
| 1 | Hispanic | Female | 3 | total_prev_as_mean | 6 | 1.376950314627359 | 1.045626463307805 |
| 1 | Hispanic | Female | 4 | diagnosed_prev_as_mean | 6 | 0.9338118978631691 | 0.8384412169677921 |
| 1 | Hispanic | Female | 4 | total_prev_as_mean | 6 | 1.294016033462045 | 0.9816732787628321 |
| 1 | Hispanic | Male | 1 | diagnosed_prev_as_mean | 6 | 1.023496183063808 | 0.903663162603171 |
| 1 | Hispanic | Male | 1 | total_prev_as_mean | 6 | 1.499355255459118 | 1.146646340414677 |
| 1 | Hispanic | Male | 2 | diagnosed_prev_as_mean | 6 | 1.017033898692058 | 0.904865632974163 |
| 1 | Hispanic | Male | 2 | total_prev_as_mean | 6 | 1.4746629810582481 | 1.125131249179619 |
| 1 | Hispanic | Male | 3 | diagnosed_prev_as_mean | 6 | 1.016129287178725 | 0.905607047322808 |
| 1 | Hispanic | Male | 3 | total_prev_as_mean | 6 | 1.4624879816671439 | 1.115057341676241 |
| 1 | Hispanic | Male | 4 | diagnosed_prev_as_mean | 6 | 0.982786183258326 | 0.8787534130249041 |
| 1 | Hispanic | Male | 4 | total_prev_as_mean | 6 | 1.414586816918369 | 1.0759402210326259 |
| 1 | NH Black | Female | 1 | diagnosed_prev_as_mean | 6 | 1.008247319284757 | 0.880067607402658 |
| 1 | NH Black | Female | 1 | total_prev_as_mean | 6 | 1.489190690966285 | 1.140203932222231 |
| 1 | NH Black | Female | 2 | diagnosed_prev_as_mean | 6 | 1.033833428890983 | 0.910074672723566 |
| 1 | NH Black | Female | 2 | total_prev_as_mean | 6 | 1.5203174090967801 | 1.159978404881578 |
| 1 | NH Black | Female | 3 | diagnosed_prev_as_mean | 6 | 1.0357224699505059 | 0.915175891094047 |
| 1 | NH Black | Female | 3 | total_prev_as_mean | 6 | 1.510332200767526 | 1.151127964648654 |
| 1 | NH Black | Female | 4 | diagnosed_prev_as_mean | 6 | 1.017020440727954 | 0.90196540607579 |
| 1 | NH Black | Female | 4 | total_prev_as_mean | 6 | 1.433254147347343 | 1.0987438380666978 |
| 1 | NH Black | Male | 1 | diagnosed_prev_as_mean | 6 | 0.973830576178296 | 0.8448662967016071 |
| 1 | NH Black | Male | 1 | total_prev_as_mean | 6 | 1.3715751301387331 | 1.054919784243696 |
| 1 | NH Black | Male | 2 | diagnosed_prev_as_mean | 6 | 1.016124195638507 | 0.888638606090119 |
| 1 | NH Black | Male | 2 | total_prev_as_mean | 6 | 1.469073503546795 | 1.126603620521099 |
| 1 | NH Black | Male | 3 | diagnosed_prev_as_mean | 6 | 1.029169649704719 | 0.903802949577126 |
| 1 | NH Black | Male | 3 | total_prev_as_mean | 6 | 1.490074469399277 | 1.141395720739372 |
| 1 | NH Black | Male | 4 | diagnosed_prev_as_mean | 6 | 1.030068693779357 | 0.908854857113717 |
| 1 | NH Black | Male | 4 | total_prev_as_mean | 6 | 1.5036123797286 | 1.148722595221198 |
| 1 | NH White | Female | 1 | diagnosed_prev_as_mean | 6 | 1.014526676512368 | 0.89787569909464 |
| 1 | NH White | Female | 1 | total_prev_as_mean | 6 | 1.492260960085779 | 1.139793864805253 |
| 1 | NH White | Female | 2 | diagnosed_prev_as_mean | 6 | 1.00528508750762 | 0.896571724250145 |
| 1 | NH White | Female | 2 | total_prev_as_mean | 6 | 1.4374930711695388 | 1.094447478182229 |
| 1 | NH White | Female | 3 | diagnosed_prev_as_mean | 6 | 0.9862925992443299 | 0.88266221895875 |
| 1 | NH White | Female | 3 | total_prev_as_mean | 6 | 1.394484056686434 | 1.060351440344808 |
| 1 | NH White | Female | 4 | diagnosed_prev_as_mean | 6 | 0.9195252007970859 | 0.825319064332505 |
| 1 | NH White | Female | 4 | total_prev_as_mean | 6 | 1.304985460410069 | 0.9903824447004159 |
| 1 | NH White | Male | 1 | diagnosed_prev_as_mean | 6 | 1.026691647323143 | 0.904242044420276 |
| 1 | NH White | Male | 1 | total_prev_as_mean | 6 | 1.485215884006279 | 1.1381149952310998 |
| 1 | NH White | Male | 2 | diagnosed_prev_as_mean | 6 | 1.0293382809091411 | 0.913428848437256 |
| 1 | NH White | Male | 2 | total_prev_as_mean | 6 | 1.493935129646745 | 1.141438327439021 |
| 1 | NH White | Male | 3 | diagnosed_prev_as_mean | 6 | 1.0194083224468269 | 0.907936111153248 |
| 1 | NH White | Male | 3 | total_prev_as_mean | 6 | 1.4773248589370969 | 1.127253131230715 |
| 1 | NH White | Male | 4 | diagnosed_prev_as_mean | 6 | 0.9714451150728171 | 0.868432147903934 |
| 1 | NH White | Male | 4 | total_prev_as_mean | 6 | 1.419665936901809 | 1.080624160821996 |
| 2 | Hispanic | Female | 1 | diagnosed_prev_as_mean | 6 | 2.29485032516333 | 1.8970287043118108 |
| 2 | Hispanic | Female | 1 | total_prev_as_mean | 6 | 3.897954268996541 | 3.3127193579892253 |

This table reports coefficients, standard errors, confidence intervals, and sample sizes for the exploratory two-way fixed-effects Medicaid expansion models.

*(Table truncated. Showing first 50 rows. Full data in accompanying CSV.)*

eTable 7. Full state-level estimates

| Year | Source | State Fips | Race/ethnicity | Sex | Income category | Diagnosed prevalence,mean | Diagnosed prevalence,lower | Diagnosed prevalence,upper | Total prevalence,mean | Total prevalence,lower | Total prevalence,upper | Undiagnosed fraction,mean | Undiagnosed fraction,lower | Undiagnosed fraction,upper |
| --- | --- | --- | --- | --- | --- | --- | --- | --- | --- | --- | --- | --- | --- | --- |
| 1999 | observed | 1 | Hispanic | Female | 1 | 0.2738686352267855 | 0.25684366769520467 | 0.2916815730014995 | 0.3452691422789856 | 0.32324730306726834 | 0.36411509515598084 | 0.20632276303482633 | 0.15743960158598122 | 0.26071439844013056 |
| 1999 | observed | 1 | Hispanic | Female | 2 | 0.22874404425140188 | 0.2130737164880821 | 0.24415624419785636 | 0.28624356005382995 | 0.2663632167703761 | 0.3046389660133946 | 0.20017810521692425 | 0.12758135331821976 | 0.25678401365337916 |
| 1999 | observed | 1 | Hispanic | Female | 3 | 0.22050106963259797 | 0.20516223685993712 | 0.2374599040670159 | 0.2718258305814991 | 0.2520250403751747 | 0.28791232683379964 | 0.18810101601996454 | 0.12475574020517892 | 0.25567425444305447 |
| 1999 | observed | 1 | Hispanic | Female | 4 | 0.18959372864227522 | 0.1754830854613682 | 0.20408372794798424 | 0.22832323389858494 | 0.2097137378373961 | 0.2415802239949252 | 0.16868138429357832 | 0.09874837418509977 | 0.23968517880234036 |
| 1999 | observed | 1 | Hispanic | Male | 1 | 0.3198938288842259 | 0.30189922655466506 | 0.33877960563576415 | 0.43124865744054497 | 0.40717987063375805 | 0.45208030645442066 | 0.2578836021653996 | 0.21617997170110143 | 0.3020223004401062 |
| 1999 | observed | 1 | Hispanic | Male | 2 | 0.27079532730826616 | 0.25362444574069903 | 0.2877878144400858 | 0.36635235552054257 | 0.3439880420305752 | 0.38761615445600084 | 0.2603352847275513 | 0.19806033984888777 | 0.3062455910625841 |
| 1999 | observed | 1 | Hispanic | Male | 3 | 0.26172060730411295 | 0.24503840575609687 | 0.28040376430020564 | 0.3501667797550712 | 0.3277470228517603 | 0.368998229856443 | 0.2520813275656423 | 0.19881495820857786 | 0.30880596323674075 |
| 1999 | observed | 1 | Hispanic | Male | 4 | 0.22736457078912287 | 0.21183884097718136 | 0.24371457297134058 | 0.3004512277045045 | 0.2787803245730079 | 0.31574572400824924 | 0.24259379511916696 | 0.18545325343593094 | 0.3009811658941014 |
| 1999 | observed | 1 | NH Black | Female | 1 | 0.4251462889005684 | 0.4057884391001848 | 0.4455907937294841 | 0.5000756231542935 | 0.4775018302537414 | 0.5237082148062399 | 0.1495410990420202 | 0.10708627909666467 | 0.19217476791484278 |
| 1999 | observed | 1 | NH Black | Female | 2 | 0.3618102302131059 | 0.3444187455990098 | 0.38122294924322137 | 0.4212507177206612 | 0.3996576974648856 | 0.44154816686324583 | 0.14065809903529247 | 0.08245352722653368 | 0.18717068135796108 |
| 1999 | observed | 1 | NH Black | Female | 3 | 0.3304359181623485 | 0.31104949975878726 | 0.35279562952498583 | 0.38754750290766765 | 0.365939449500428 | 0.4050971109671023 | 0.14692447189687266 | 0.09531359890012199 | 0.20118339655976955 |
| 1999 | observed | 1 | NH Black | Female | 4 | 0.2872351986332474 | 0.2669713641494169 | 0.3054733978937121 | 0.3312482117041342 | 0.30790395105991014 | 0.34884179693177186 | 0.13211752020221307 | 0.060432233871958466 | 0.20549393566031915 |
| 1999 | observed | 1 | NH Black | Male | 1 | 0.47851501052177264 | 0.45860629122894137 | 0.4989204211218814 | 0.5917905585874598 | 0.5691557139807184 | 0.6156380288962107 | 0.1912150987827528 | 0.15562466237323694 | 0.2258304467913885 |
| 1999 | observed | 1 | NH Black | Male | 2 | 0.4131178637509016 | 0.39492716683138174 | 0.4333922883108983 | 0.5117715823162875 | 0.4892163853660027 | 0.5331010484529827 | 0.1924596575212456 | 0.14261471815646795 | 0.2311823538773533 |
| 1999 | observed | 1 | NH Black | Male | 3 | 0.3801985469961806 | 0.3601292476492992 | 0.4037684529132769 | 0.47646315175822024 | 0.4530738630011523 | 0.4957788317073344 | 0.2017341993731956 | 0.15645036826157543 | 0.24544808381716207 |
| 1999 | observed | 1 | NH Black | Male | 4 | 0.33425668387033375 | 0.3128758911966083 | 0.3538735335036022 | 0.4160184434158055 | 0.3904568148806433 | 0.4350121821100633 | 0.19601033916134514 | 0.1346145005819585 | 0.2557700565185858 |
| 1999 | observed | 1 | NH White | Female | 1 | 0.29543591494481564 | 0.27784909626832105 | 0.3145459823560257 | 0.3974166387757993 | 0.37406231630067804 | 0.41825036928641646 | 0.2562439808636525 | 0.2123234795277648 | 0.3038846293622765 |
| 1999 | observed | 1 | NH White | Female | 2 | 0.250968745147918 | 0.2348028393298305 | 0.26644950877117224 | 0.3206091689249734 | 0.30016560363035816 | 0.3400145132760841 | 0.2165982087687012 | 0.15632948970559168 | 0.26603025747154335 |
| 1999 | observed | 1 | NH White | Female | 3 | 0.22560259029479757 | 0.20937022700549246 | 0.2430776481173894 | 0.28926250142232635 | 0.26982582607606914 | 0.30360051348158634 | 0.2195277771686145 | 0.16736378496294407 | 0.2835911578588425 |
| 1999 | observed | 1 | NH White | Female | 4 | 0.18485738465624013 | 0.16993917589169213 | 0.19873407092750978 | 0.23700916507031508 | 0.21807981757283199 | 0.25197454651078655 | 0.21916389534077044 | 0.14384782782153416 | 0.29445732340152014 |
| 1999 | observed | 1 | NH White | Male | 1 | 0.3430376336027778 | 0.32461247995104603 | 0.363006623055273 | 0.4868669337615696 | 0.46204802739139017 | 0.5092218981835264 | 0.29516343201450884 | 0.25609200949445204 | 0.33419638778214644 |
| 1999 | observed | 1 | NH White | Male | 2 | 0.29509592379400695 | 0.2777046160083947 | 0.31194440079717856 | 0.40439367527983755 | 0.38170306129025533 | 0.42638631283359407 | 0.26983736561645927 | 0.21781349066980543 | 0.3113037815747275 |
| 1999 | observed | 1 | NH White | Male | 3 | 0.2673415443330288 | 0.24978751669726568 | 0.28654822971992583 | 0.36972611522246085 | 0.3479480043796811 | 0.38645263536112684 | 0.27653448688474674 | 0.231604102105883 | 0.328632219952308 |
| 1999 | observed | 1 | NH White | Male | 4 | 0.22205308618734432 | 0.20556370923121248 | 0.2376236164323352 | 0.31048809689566115 | 0.2885757142429309 | 0.327837031408733 | 0.28420349345499846 | 0.2193239917522544 | 0.3453799102277649 |
| 1999 | observed | 2 | Hispanic | Female | 1 | 0.2272640152175063 | 0.20638621642186047 | 0.2524475926673688 | 0.2599511468792706 | 0.23527564619505886 | 0.28701982539356496 | 0.12368573896581334 | 0.016002388561667115 | 0.2351433213895509 |
| 1999 | observed | 2 | Hispanic | Female | 2 | 0.19118326321087362 | 0.1706874200841696 | 0.21043248001675424 | 0.22352985675363388 | 0.20396650188366405 | 0.24547964813887235 | 0.14251309466300474 | 0.03878420825329598 | 0.2654502706043821 |
| 1999 | observed | 2 | Hispanic | Female | 3 | 0.1806617753733661 | 0.1617547935035173 | 0.19830708521446822 | 0.21140902865183192 | 0.19292071549060086 | 0.23852097472178574 | 0.14343248334137962 | 0.03906587758398551 | 0.2909311640774044 |
| 1999 | observed | 2 | Hispanic | Female | 4 | 0.16814286633111852 | 0.15242005626283195 | 0.18465476906819125 | 0.2041286215215089 | 0.18609090938278217 | 0.23036678292458163 | 0.1742982382772952 | 0.04491155298614336 | 0.29439266853385737 |
| 1999 | observed | 2 | Hispanic | Male | 1 | 0.26915675037529607 | 0.2463790623440881 | 0.29704799298165546 | 0.33649266545947976 | 0.30437716632548584 | 0.36669500953983203 | 0.198561320050145 | 0.09949824089847166 | 0.29149931095739845 |
| 1999 | observed | 2 | Hispanic | Male | 2 | 0.22913633639804562 | 0.20615611040296633 | 0.25056955403963865 | 0.2948664779969386 | 0.27180292389822014 | 0.3200202366387174 | 0.2213656409455519 | 0.13760594536569903 | 0.32185308889529207 |
| 1999 | observed | 2 | Hispanic | Male | 3 | 0.21732740892874713 | 0.19618350543419621 | 0.23764575044330696 | 0.2807170969682752 | 0.25920381685177224 | 0.3121488535440716 | 0.22439999461936644 | 0.13936248813569999 | 0.3446927753405916 |
| 1999 | observed | 2 | Hispanic | Male | 4 | 0.20318951781004396 | 0.18554028919368548 | 0.2221793956033286 | 0.27215666478863604 | 0.2505895326793479 | 0.30236225564674624 | 0.2520139782015146 | 0.143687204800468 | 0.34961170985269896 |
| 1999 | observed | 2 | NH Black | Female | 1 | 0.3679076065887593 | 0.3403756291312112 | 0.3993695327458213 | 0.40098912758340505 | 0.37065750256597707 | 0.43370725454729797 | 0.08121501218239549 | 0 | 0.18279668431996748 |
| 1999 | observed | 2 | NH Black | Female | 2 | 0.313505274947619 | 0.2840382622217103 | 0.3371093296266451 | 0.3453955166076297 | 0.3217382250365288 | 0.37195658603978593 | 0.09083779339396186 | 0 | 0.20806864525043645 |
| 1999 | observed | 2 | NH Black | Female | 3 | 0.28000576570515234 | 0.25691465274076464 | 0.30396404824050044 | 0.31471275394949483 | 0.2922875764375845 | 0.34392951512625847 | 0.10896585336534718 | 0.012130961140704055 | 0.23814627251058273 |
| 1999 | observed | 2 | NH Black | Female | 4 | 0.2595389204782881 | 0.237646004128172 | 0.2822747880356238 | 0.30152730032194375 | 0.2794859061717545 | 0.3301246935660651 | 0.13786559932613465 | 0.008809236154685247 | 0.2560469528310895 |
| 1999 | observed | 2 | NH Black | Male | 1 | 0.41945994057135805 | 0.3910088412558398 | 0.4524822842877406 | 0.4901854546755395 | 0.4547023429309335 | 0.524088336393991 | 0.1432934996977597 | 0.060926653546089525 | 0.22536537795673592 |
| 1999 | observed | 2 | NH Black | Male | 2 | 0.3622686863099911 | 0.3308440839351171 | 0.38765519999731907 | 0.4312865113137069 | 0.40421043263105844 | 0.45936406627023596 | 0.15896639900174755 | 0.0800480272014941 | 0.25583118519310954 |
| 1999 | observed | 2 | NH Black | Male | 3 | 0.3264852355173151 | 0.30186054577891325 | 0.35226540421362496 | 0.39790527631039346 | 0.3734257892614471 | 0.42976887092892513 | 0.17857354576919213 | 0.0986122969725424 | 0.28444780416178245 |
| 1999 | observed | 2 | NH Black | Male | 4 | 0.3043944871152469 | 0.28054566473375625 | 0.3289042806277894 | 0.38334997337260723 | 0.3585691816968628 | 0.4142911449195883 | 0.2049973565559851 | 0.09697989711558802 | 0.302816195980341 |
| 1999 | observed | 2 | NH White | Female | 1 | 0.24677558265392688 | 0.22558842574119525 | 0.2732249344314881 | 0.3058469911072197 | 0.2780926837915386 | 0.33558455287542543 | 0.1914509246247375 | 0.0900739325406181 | 0.2939882742924499 |
| 1999 | observed | 2 | NH White | Female | 2 | 0.21115791445519558 | 0.1880648278503757 | 0.23055328339908954 | 0.2537823352855853 | 0.23294659683001412 | 0.276659313879543 | 0.16608300829737946 | 0.06419668830855803 | 0.2851071042183969 |
| 1999 | observed | 2 | NH White | Female | 3 | 0.1851586342905507 | 0.1668366957121628 | 0.2039038532841031 | 0.22659060315537882 | 0.20834801375812706 | 0.25219047945283085 | 0.18122006814303393 | 0.07944052666148765 | 0.31368451823724686 |
| 1999 | observed | 2 | NH White | Female | 4 | 0.1637869376367426 | 0.14848655163548918 | 0.18087266625640222 | 0.21224692263324396 | 0.19273947851529477 | 0.2365078520458484 | 0.22661679122339146 | 0.09687710277490366 | 0.34231714467241164 |
| 1999 | observed | 2 | NH White | Male | 1 | 0.2905180322654628 | 0.2676211480221896 | 0.31983142306332407 | 0.388110543030984 | 0.3569841416871492 | 0.42020026907825103 | 0.2502790968435108 | 0.16619445004396222 | 0.3330991384663646 |
| 1999 | observed | 2 | NH White | Male | 2 | 0.25138019447194476 | 0.2257348918456198 | 0.27276390964619207 | 0.32969339242679263 | 0.305934688594225 | 0.355097831741783 | 0.236210219703416 | 0.15213437715053152 | 0.33471064004888307 |
| 1999 | observed | 2 | NH White | Male | 3 | 0.22238342499154234 | 0.2019629580898552 | 0.24388537240167257 | 0.29843094674956633 | 0.27743733831527945 | 0.3278082438456277 | 0.2536769683219434 | 0.1695091536445251 | 0.3623558814430539 |
| 1999 | observed | 2 | NH White | Male | 4 | 0.1982448664568402 | 0.18077473212783743 | 0.21752957458644073 | 0.28170354940107667 | 0.2585157153084132 | 0.3094462687502939 | 0.2950625860076565 | 0.18599752332895453 | 0.3910198492901652 |
| 1999 | observed | 4 | Hispanic | Female | 1 | 0.16340969389042415 | 0.14816035952209083 | 0.18217199609669915 | 0.17338002173313657 | 0.1604862390390916 | 0.18897431784830165 | 0.056420923789336365 | 0 | 0.17723937043345883 |
| 1999 | observed | 4 | Hispanic | Female | 2 | 0.13859646539004958 | 0.12428490587380858 | 0.1541592806134367 | 0.1510147094685617 | 0.14077977052873505 | 0.16714069458563766 | 0.08085719907863867 | 0 | 0.19443340218357907 |

This file contains complete state-year-subgroup estimates for diagnosed prevalence, total prevalence, and the undiagnosed fraction, including observed and forecast source flags. It is the authoritative machine-readable output for reproducing maps, time-series figures, and disparity summaries.

*(Table truncated. Showing first 50 rows. Full data in accompanying CSV.)*

eTable 8. Medicaid DID full results

| **Outcome** | **Model** | **Subgroup** | **Term** | **Estimate** | **Standard error** | **Statistic** | **P value** | **95% CI, low** | **95% CI, high** | **Estimate**  **(95% CI)** | **No. observations** | **No. states** |
| --- | --- | --- | --- | --- | --- | --- | --- | --- | --- | --- | --- | --- |
| diagnosed_prev_as_mean | twfe_post2014_cluster_state | all_income | did_post2014 | -0.00585782 | 0.00452854121727578 | -1.293533505 | 0.201770677930728 | -0.014953663 | 0.00323802293355044 | -0.0059 (-0.0150, 0.0032) | 16209 | 51 |
| diagnosed_prev_as_mean | twfe_post2014_cluster_state | income_cat_1 | did_post2014 | -0.007771548 | 0.00670449313988261 | -1.159155132 | 0.2518989495641018 | -0.021237918 | 0.00569482315843248 | -0.0078 (-0.0212, 0.0057) | 4060 | 51 |
| diagnosed_prev_as_mean | twfe_post2014_cluster_state | income_cat_2 | did_post2014 | -0.00355818 | 0.00629729326166185 | -0.565033163 | 0.574577802081049 | -0.016206665 | 0.00909030623165251 | -0.0036 (-0.0162, 0.0091) | 4082 | 51 |
| diagnosed_prev_as_mean | twfe_post2014_cluster_state | income_cat_3 | did_post2014 | -0.001172631 | 0.00661223859244587 | -0.177342543 | 0.8599558154702674 | -0.014453703 | 0.01210844086740616 | -0.0012 (-0.0145, 0.0121) | 4077 | 51 |
| diagnosed_prev_as_mean | twfe_post2014_cluster_state | income_cat_4 | did_post2014 | -0.00475814 | 0.00416249039525705 | -1.143099418 | 0.2584411891563806 | -0.013118748 | 0.00360246766214462 | -0.0048 (-0.0131, 0.0036) | 3990 | 51 |
| total_prev_as_mean | twfe_post2014_cluster_state | all_income | did_post2014 | -0.004502775 | 0.00547152634823672 | -0.822946712 | 0.4144460716798962 | -0.015492659 | 0.00648710948427277 | -0.0045 (-0.0155, 0.0065) | 16209 | 51 |
| total_prev_as_mean | twfe_post2014_cluster_state | income_cat_1 | did_post2014 | -0.006546138 | 0.00763312881122346 | -0.857595694 | 0.3952079376193157 | -0.021877729 | 0.00878545203074076 | -0.0065 (-0.0219, 0.0088) | 4060 | 51 |
| total_prev_as_mean | twfe_post2014_cluster_state | income_cat_2 | did_post2014 | -0.001874072 | 0.00776928081805797 | -0.241215691 | 0.8103744153671545 | -0.017479132 | 0.01373098733969323 | -0.0019 (-0.0175, 0.0137) | 4082 | 51 |
| total_prev_as_mean | twfe_post2014_cluster_state | income_cat_3 | did_post2014 | 4.1464439543789937e-4 | 0.00824122178796025 | 0.05031346153596553 | 0.9600730560941162 | -0.016138337 | 0.01696762551248879 | 0.0004 (-0.0161, 0.0170) | 4077 | 51 |
| total_prev_as_mean | twfe_post2014_cluster_state | income_cat_4 | did_post2014 | -0.004944578 | 0.00526700525274216 | -0.938783601 | 0.35235493113480354 | -0.01552367 | 0.00563451323553348 | -0.0049 (-0.0155, 0.0056) | 3990 | 51 |
| undiagnosed_frac_as_mean | twfe_post2014_cluster_state | all_income | did_post2014 | 0.0035372070300847 | 0.0014100091556561 | 2.5086411786019767 | 0.01540790204764392 | 7.051202923461395e-4 | 0.00636929376782327 | 0.0035 (0.0007, 0.0064) | 16209 | 51 |
| undiagnosed_frac_as_mean | twfe_post2014_cluster_state | income_cat_1 | did_post2014 | 0.0046087061565289 | 0.00207659045145595 | 2.219362105463603 | 0.03102778395087186 | 4.37751483155612e-4 | 0.0087796608299022 | 0.0046 (0.0004, 0.0088) | 4060 | 51 |
| undiagnosed_frac_as_mean | twfe_post2014_cluster_state | income_cat_2 | did_post2014 | 0.00261038248564654 | 0.00184095576709306 | 1.4179495956974737 | 0.16240798460030878 | -0.001087286 | 0.00630805096661576 | 0.0026 (-0.0011, 0.0063) | 4082 | 51 |
| undiagnosed_frac_as_mean | twfe_post2014_cluster_state | income_cat_3 | did_post2014 | 0.00116680962344487 | 0.00124223155392842 | 0.9392851274425976 | 0.35209997949065863 | -0.001328286 | 0.00366190513042689 | 0.0012 (-0.0013, 0.0037) | 4077 | 51 |
| undiagnosed_frac_as_mean | twfe_post2014_cluster_state | income_cat_4 | did_post2014 | 1.1714899969655836e-4 | 7.659792208163597e-4 | 0.15294017972407156 | 0.8790609983498181 | -0.001421366 | 0.00165566354334709 | 0.0001 (-0.0014, 0.0017) | 3990 | 51 |

This table reports coefficients, standard errors, confidence intervals, and sample sizes for the exploratory two-way fixed-effects Medicaid expansion models.

eTable 9. Medicaid event-study coefficients

| **Outcome** | **Model** | **Subgroup** | **Event time** | **Term** | **Estimate** | **Standard error** | **95% CI, low** | **95% CI, high** | **Estimate(95% CI)** | **No. observations** | **No. states** |
| --- | --- | --- | --- | --- | --- | --- | --- | --- | --- | --- | --- |
| diagnosed_prev_as_mean | event_study_cluster_state | all_income | -5 | evt_m5 | 0.00680433906248936 | 0.00409590430338653 | -0.001422527 | 0.0150312049733491 | 0.0068 (-0.0014, 0.0150) | 16209 | 51 |
| diagnosed_prev_as_mean | event_study_cluster_state | all_income | -4 | evt_m4 | 4.1027748981098606e-4 | 0.00662418441909271 | -0.012894788 | 0.01371534346501553 | 0.0004 (-0.0129, 0.0137) | 16209 | 51 |
| diagnosed_prev_as_mean | event_study_cluster_state | all_income | -3 | evt_m3 | -0.001206913 | 0.00359275423585269 | -0.008423173 | 0.00600934583965656 | -0.0012 (-0.0084, 0.0060) | 16209 | 51 |
| diagnosed_prev_as_mean | event_study_cluster_state | all_income | -2 | evt_m2 | -0.006463145 | 0.00494251661446322 | -0.016390481 | 0.00346419213088165 | -0.0065 (-0.0164, 0.0035) | 16209 | 51 |
| diagnosed_prev_as_mean | event_study_cluster_state | all_income | 0 | evt_p0 | 0.00311034506865743 | 0.00511297287581399 | -0.007159363 | 0.01338005332829766 | 0.0031 (-0.0072, 0.0134) | 16209 | 51 |
| diagnosed_prev_as_mean | event_study_cluster_state | all_income | 1 | evt_p1 | -5.38E-04 | 0.00377858532169361 | -0.008127112 | 0.00705191213352605 | -0.0005 (-0.0081, 0.0071) | 16209 | 51 |
| diagnosed_prev_as_mean | event_study_cluster_state | all_income | 2 | evt_p2 | 0.00501048320394492 | 0.00544313045352501 | -0.005922366 | 0.01594333247472573 | 0.0050 (-0.0059, 0.0159) | 16209 | 51 |
| diagnosed_prev_as_mean | event_study_cluster_state | all_income | 3 | evt_p3 | -0.003202892 | 0.00378441169020396 | -0.010804107 | 0.0043983222362885 | -0.0032 (-0.0108, 0.0044) | 16209 | 51 |
| diagnosed_prev_as_mean | event_study_cluster_state | all_income | 4 | evt_p4 | 0.00317537947282898 | 0.00452354847042904 | -0.005910435 | 0.01226119397213868 | 0.0032 (-0.0059, 0.0123) | 16209 | 51 |
| diagnosed_prev_as_mean | event_study_cluster_state | all_income | 5 | evt_p5 | -0.006714352 | 0.0036723036453196 | -0.014090391 | 6.61687024162058e-4 | -0.0067 (-0.0141, 0.0007) | 16209 | 51 |
| total_prev_as_mean | event_study_cluster_state | all_income | -5 | evt_m5 | 0.00804117962109583 | 0.00476378703034123 | -0.001527168 | 0.01760952746899514 | 0.0080 (-0.0015, 0.0176) | 16209 | 51 |
| total_prev_as_mean | event_study_cluster_state | all_income | -4 | evt_m4 | 0.00186867288827362 | 0.0084208035212023 | -0.015045009 | 0.01878235453199469 | 0.0019 (-0.0150, 0.0188) | 16209 | 51 |
| total_prev_as_mean | event_study_cluster_state | all_income | -3 | evt_m3 | -3.40E-04 | 0.00473387171646708 | -0.009848362 | 0.00916816059866358 | -0.0003 (-0.0098, 0.0092) | 16209 | 51 |
| total_prev_as_mean | event_study_cluster_state | all_income | -2 | evt_m2 | -0.006508761 | 0.00609347748004028 | -0.01874787 | 0.00573034905715441 | -0.0065 (-0.0187, 0.0057) | 16209 | 51 |
| total_prev_as_mean | event_study_cluster_state | all_income | 0 | evt_p0 | 0.00626061349805718 | 0.00613597799412434 | -0.006063861 | 0.01858508800980539 | 0.0063 (-0.0061, 0.0186) | 16209 | 51 |
| total_prev_as_mean | event_study_cluster_state | all_income | 1 | evt_p1 | 0.0013623197093468 | 0.00443257429775781 | -0.007540768 | 0.01026540720517189 | 0.0014 (-0.0075, 0.0103) | 16209 | 51 |
| total_prev_as_mean | event_study_cluster_state | all_income | 2 | evt_p2 | 0.00812839486817588 | 0.0063964777564257 | -0.004719309 | 0.02097609855119456 | 0.0081 (-0.0047, 0.0210) | 16209 | 51 |
| total_prev_as_mean | event_study_cluster_state | all_income | 3 | evt_p3 | -0.002078988 | 0.00479912147083165 | -0.011718307 | 0.00756033151134952 | -0.0021 (-0.0117, 0.0076) | 16209 | 51 |
| total_prev_as_mean | event_study_cluster_state | all_income | 4 | evt_p4 | 0.0062374081190023 | 0.00548736607332047 | -0.004784291 | 0.0172591072470027 | 0.0062 (-0.0048, 0.0173) | 16209 | 51 |
| total_prev_as_mean | event_study_cluster_state | all_income | 5 | evt_p5 | -0.004876999 | 0.00444477645934411 | -0.013804595 | 0.00405059758058507 | -0.0049 (-0.0138, 0.0041) | 16209 | 51 |
| undiagnosed_frac_as_mean | event_study_cluster_state | all_income | -5 | evt_m5 | 1.837744141174902e-4 | 0.00102372806787397 | -0.001872444 | 0.00223999275315906 | 0.0002 (-0.0019, 0.0022) | 16209 | 51 |
| undiagnosed_frac_as_mean | event_study_cluster_state | all_income | -4 | evt_m4 | 0.00365661160838587 | 0.0011458281226018 | 0.00135514809183272 | 0.00595807512493903 | 0.0037 (0.0014, 0.0060) | 16209 | 51 |
| undiagnosed_frac_as_mean | event_study_cluster_state | all_income | -3 | evt_m3 | 0.0027302892100352 | 9.83076407746863e-4 | 7.557221333639574e-4 | 0.00470485628670644 | 0.0027 (0.0008, 0.0047) | 16209 | 51 |
| undiagnosed_frac_as_mean | event_study_cluster_state | all_income | -2 | evt_m2 | 0.0041710091554457 | 0.00153584063213303 | 0.00108618245904031 | 0.0072558358518511 | 0.0042 (0.0011, 0.0073) | 16209 | 51 |
| undiagnosed_frac_as_mean | event_study_cluster_state | all_income | 0 | evt_p0 | 0.00412312709165351 | 0.00154977612125211 | 0.00101031014159639 | 0.00723594404171062 | 0.0041 (0.0010, 0.0072) | 16209 | 51 |
| undiagnosed_frac_as_mean | event_study_cluster_state | all_income | 1 | evt_p1 | 0.00195269071525941 | 8.39193725913019e-4 | 2.6712051025903406e-4 | 0.00363826092025979 | 0.0020 (0.0003, 0.0036) | 16209 | 51 |
| undiagnosed_frac_as_mean | event_study_cluster_state | all_income | 2 | evt_p2 | 0.0047346841503668 | 0.00132929714739396 | 0.00206471225227911 | 0.00740465604845449 | 0.0047 (0.0021, 0.0074) | 16209 | 51 |
| undiagnosed_frac_as_mean | event_study_cluster_state | all_income | 3 | evt_p3 | 0.00447224289960283 | 0.00213246137419399 | 1.890681752625724e-4 | 0.00875541762394309 | 0.0045 (0.0002, 0.0088) | 16209 | 51 |
| undiagnosed_frac_as_mean | event_study_cluster_state | all_income | 4 | evt_p4 | 0.00438169474293616 | 0.00110949997708018 | 0.00215319845409616 | 0.00661019103177616 | 0.0044 (0.0022, 0.0066) | 16209 | 51 |
| undiagnosed_frac_as_mean | event_study_cluster_state | all_income | 5 | evt_p5 | 0.00461340525103191 | 0.00104657826873918 | 0.00251129093282918 | 0.00671551956923463 | 0.0046 (0.0025, 0.0067) | 16209 | 51 |

Event-time coefficients are reported relative to the pre-expansion reference period and are presented with 95% confidence intervals.

eTable 10. National income-related inequality metrics for total and diagnosed hypertension prevalence at selected years

| Year | Source | SII — Total hypertension, pp (95% UI) | CI — Total hypertension (95% UI) | SII — Diagnosed hypertension, pp (95% UI) | CI — Diagnosed hypertension (95% UI) |
| --- | --- | --- | --- | --- | --- |
| 1999 | observed | -13.68 (-16.63, -10.73) | -0.069 (-0.084, -0.054) | -10.61 (-13.22, -8.00) | -0.070 (-0.087, -0.053) |
| 2023 | observed | -14.10 (-16.84, -11.39) | -0.058 (-0.070, -0.047) | -12.28 (-14.94, -9.63) | -0.060 (-0.074, -0.047) |
| 2035 | forecast | -13.44 (-52.23, 25.28) | -0.051 (-0.212, 0.078) | -12.19 (-47.40, 23.24) | -0.058 (-0.254, 0.095) |

SII is expressed in percentage points (pp). CI indicates the relative concentration of hypertension burden across the income distribution.

eTable 11. Race/ethnicity disparity metrics by sex at selected years

| Year | Source | Sex | NH Black minus NH White gap in total prevalence, pp (95% UI) | Race/ethnicity range in total prevalence, pp (95% UI) | NH Black minus NH White gap in undiagnosed fraction, pp (95% UI) | Race/ethnicity range in undiagnosed fraction, pp (95% UI) |
| --- | --- | --- | --- | --- | --- | --- |
| 1999 | observed | Female | 12.08 (8.57, 15.59) | 13.45 (9.98, 16.86) | -8.53 (-22.26, 5.48) | 8.53 (-5.48, 22.26) |
| 2023 | observed | Female | 12.45 (9.60, 15.35) | 13.64 (10.82, 16.42) | -6.82 (-17.19, 4.01) | 6.82 (-4.01, 17.19) |
| 2035 | forecast | Female | 12.47 (-28.19, 50.18) | 14.83 (-25.22, 51.81) | -4.07 (-60.85, 53.86) | 4.07 (-53.86, 60.85) |
| 1999 | observed | Male | 13.18 (9.39, 16.97) | 13.82 (10.03, 17.56) | -8.75 (-20.47, 3.10) | 8.75 (-3.10, 20.47) |
| 2023 | observed | Male | 13.34 (10.30, 16.42) | 14.55 (11.54, 17.52) | -7.53 (-16.61, 1.69) | 7.53 (-1.69, 16.61) |
| 2035 | forecast | Male | 12.25 (-28.81, 49.69) | 15.18 (-25.59, 52.49) | -5.07 (-60.67, 52.58) | 5.07 (-52.58, 60.67) |

eTable 12. National race/ethnicity disparity metrics at selected years

| Year | Source | NH Black minus NH White gap in total prevalence, pp (95% UI) | Race/ethnicity range in total prevalence, pp (95% UI) | NH Black minus NH White gap in undiagnosed fraction, pp (95% UI) | Race/ethnicity range in undiagnosed fraction, pp (95% UI) |
| --- | --- | --- | --- | --- | --- |
| 1999 | observed | 12.63 (8.98, 16.28) | 13.64 (10.01, 17.21) | -8.64 (-21.37, 4.29) | 8.64 (-4.29, 21.37) |
| 2023 | observed | 12.90 (9.95, 15.89) | 14.10 (11.18, 16.97) | -7.17 (-16.90, 2.85) | 7.17 (-2.85, 16.90) |
| 2035 | forecast | 12.36 (-28.50, 49.94) | 15.01 (-25.40, 52.15) | -4.57 (-60.76, 53.22) | 4.57 (-53.22, 60.76) |

eTable 13. Forecast validation performance by race/ethnicity and sex

| **Outcome** | **Race/ethnicity** | **Sex** | **No. groups** | **RMSE mean, pp** | **RMSE median, pp** | **RMSE P10, pp** | **RMSE P90, pp** | **MAE mean, pp** | **Mean 95% UI coverage, %** |
| --- | --- | --- | --- | --- | --- | --- | --- | --- | --- |
| diagnosed_prev_as_mean | Hispanic | Female | 204 | 1.8270318571585984 | 1.4570509488164824 | 0.7317347405625685 | 3.342725471469908 | 1.5696662195183977 | 88.92156862745098 |
| diagnosed_prev_as_mean | Hispanic | Male | 204 | 1.9620586349342513 | 1.5880035547708442 | 0.7902466284315836 | 3.5584293983684097 | 1.6865441189660946 | 89.31372549019609 |
| diagnosed_prev_as_mean | NH Black | Female | 204 | 2.1189243055896494 | 1.7653940224208144 | 0.8522569166157207 | 3.805608183169716 | 1.8244268290773187 | 89.0767973856209 |
| diagnosed_prev_as_mean | NH Black | Male | 204 | 2.1663166781362264 | 1.8038807040051008 | 0.8928160453949832 | 3.8474176883762436 | 1.8633806257019265 | 89.16666666666667 |
| diagnosed_prev_as_mean | NH White | Female | 204 | 1.8586806795527089 | 1.4478039192444991 | 0.7578742408844491 | 3.3669598094045106 | 1.597450198001242 | 88.80718954248367 |
| diagnosed_prev_as_mean | NH White | Male | 204 | 1.986079836597077 | 1.5753845002482205 | 0.8087578114907706 | 3.6069441769536246 | 1.706774093804213 | 88.80718954248368 |
| total_prev_as_mean | Hispanic | Female | 204 | 2.895843180548626 | 2.2371879659186003 | 1.118670468904339 | 5.10626574447839 | 2.4151753399050855 | 88.2843137254902 |
| total_prev_as_mean | Hispanic | Male | 204 | 3.0974009855175124 | 2.5108436578485938 | 1.3003287381352964 | 5.192291639992992 | 2.582129445977835 | 89.42810457516339 |
| total_prev_as_mean | NH Black | Female | 204 | 3.2969042532700734 | 2.5144677885132656 | 1.3549413381726247 | 5.605670808450688 | 2.7697994677581805 | 87.80228758169936 |
| total_prev_as_mean | NH Black | Male | 204 | 3.2271439729164353 | 2.703101448183837 | 1.445526867474194 | 5.484894103946249 | 2.6946304449811054 | 90.06535947712419 |
| total_prev_as_mean | NH White | Female | 204 | 2.9368059140512237 | 2.3785126859084764 | 1.2011973076620606 | 5.046960990937519 | 2.445770674582269 | 89.34640522875817 |
| total_prev_as_mean | NH White | Male | 204 | 3.1472329989611345 | 2.556827667098623 | 1.3576313905272883 | 5.132001549589733 | 2.6242186544144235 | 89.36274509803921 |

eTable 14. Changes in total and diagnosed prevalence, and undiagnosed fraction

| Race/ethnicity | Sex | Change in total prevalence  1999 to 2023, pp | Change in total prevalence  2023 to 2035, pp | Change in diagnosed prevalence  1999 to 2023, pp | Change in undiagnosed fraction  2023 to 2035, pp |
| --- | --- | --- | --- | --- | --- |
| Hispanic | Female | 4.25 | 8.71 | 5.91 | 5.13 |
| Hispanic | Male | 4.26 | 6.97 | 6.04 | -0.61 |
| NH Black | Female | 4.45 | 9.9 | 6.41 | 6.71 |
| NH Black | Male | 4.99 | 7.6 | 7.03 | 1.84 |
| NH White | Female | 4.08 | 9.89 | 5.53 | 3.96 |
| NH White | Male | 4.83 | 8.68 | 6.16 | -0.62 |

eFigures

eFigure 1. Narrative graphical abstract of the analytic story

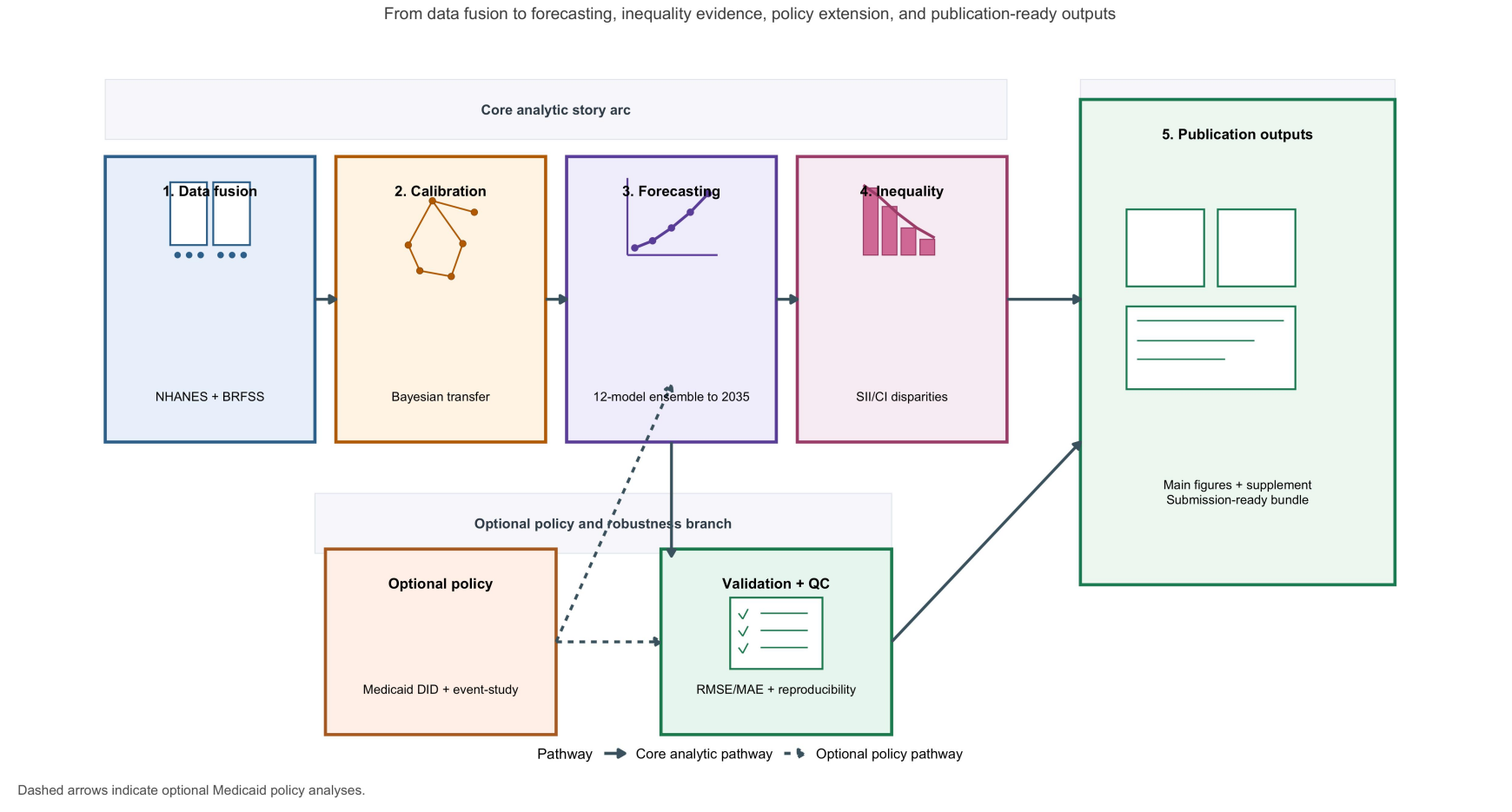

eFigure 2. Forecast validation RMSE distribution by income group

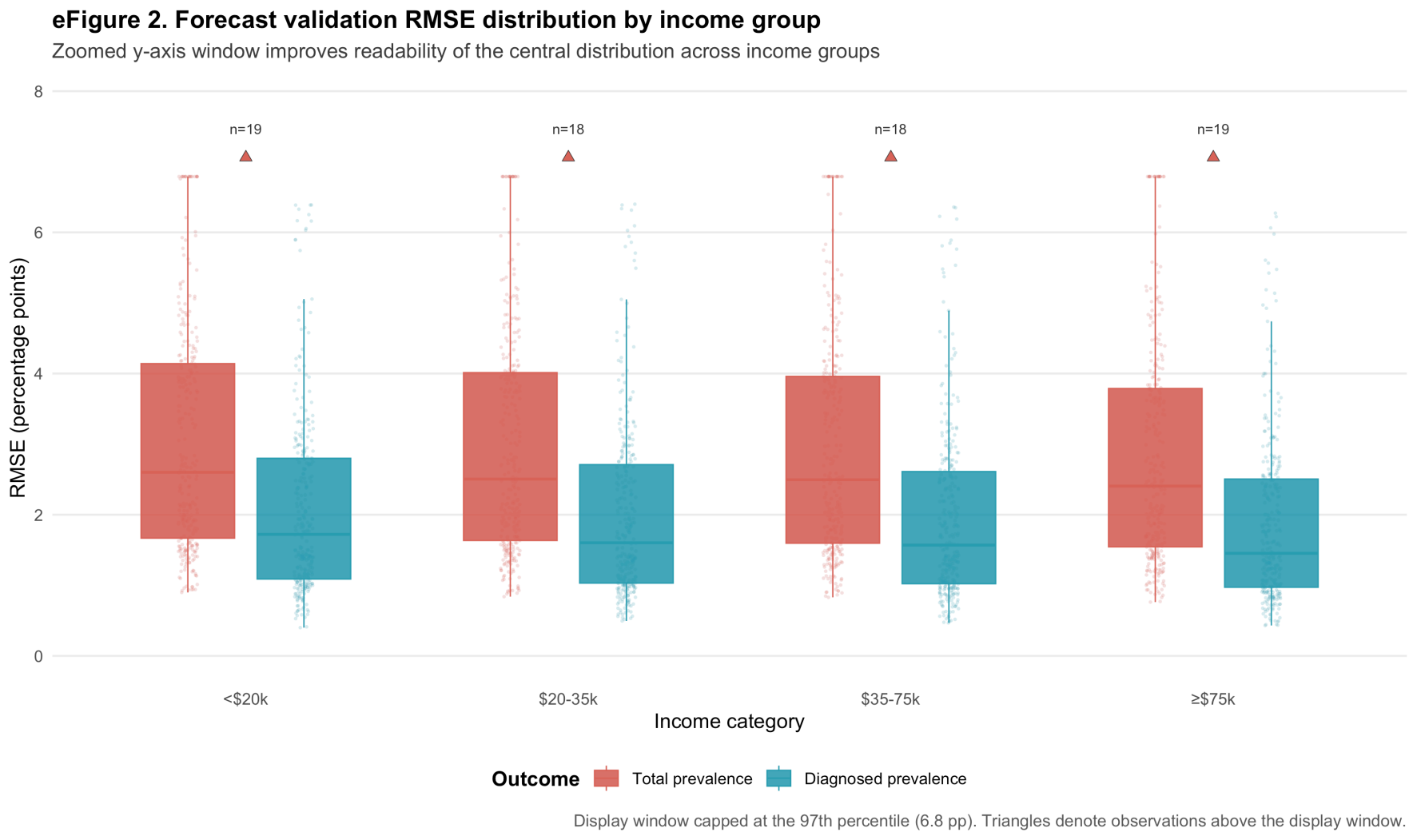

eFigure 3. Forecast validation MAE distribution by income group

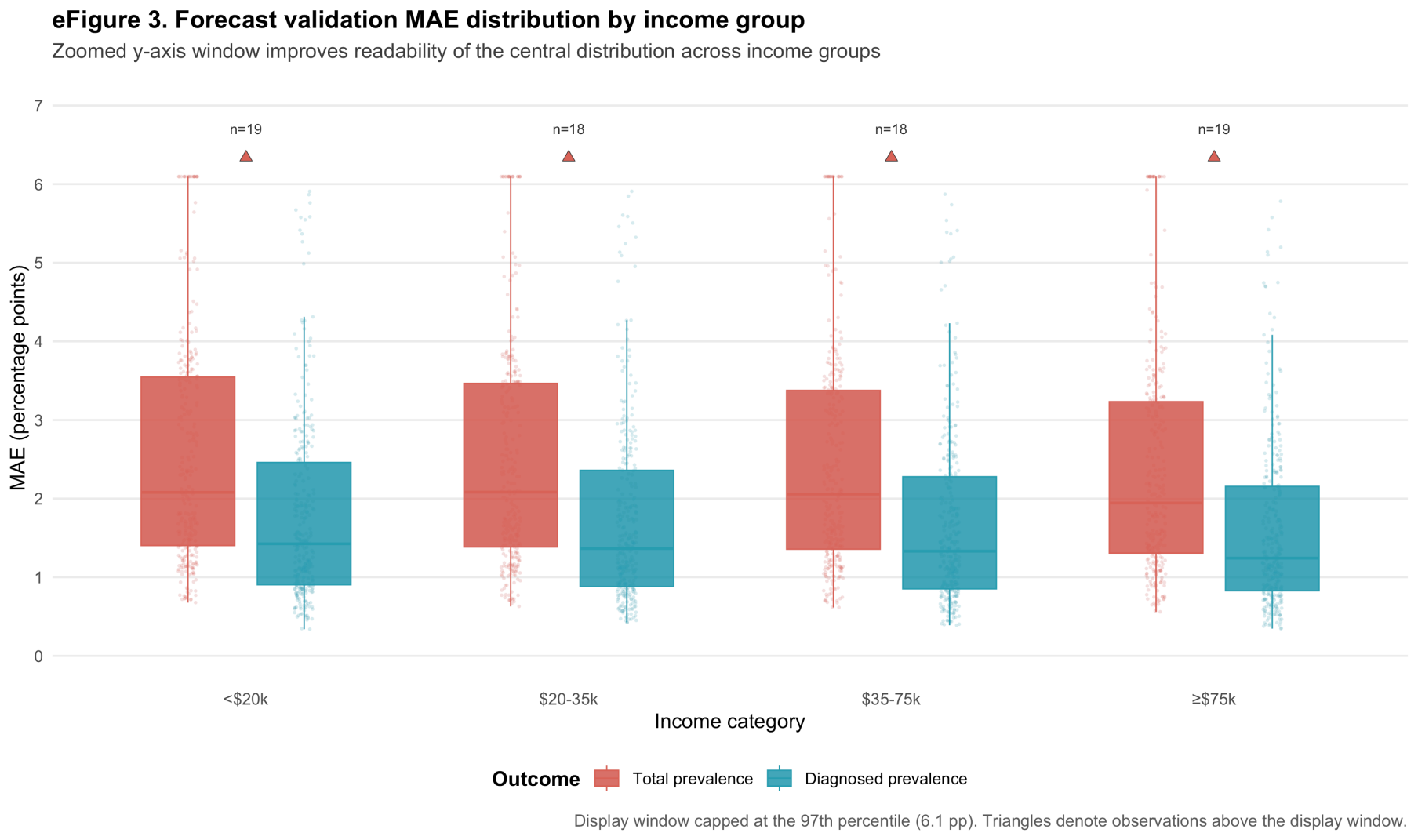

eFigure 4. Ensemble diagnostics dashboard

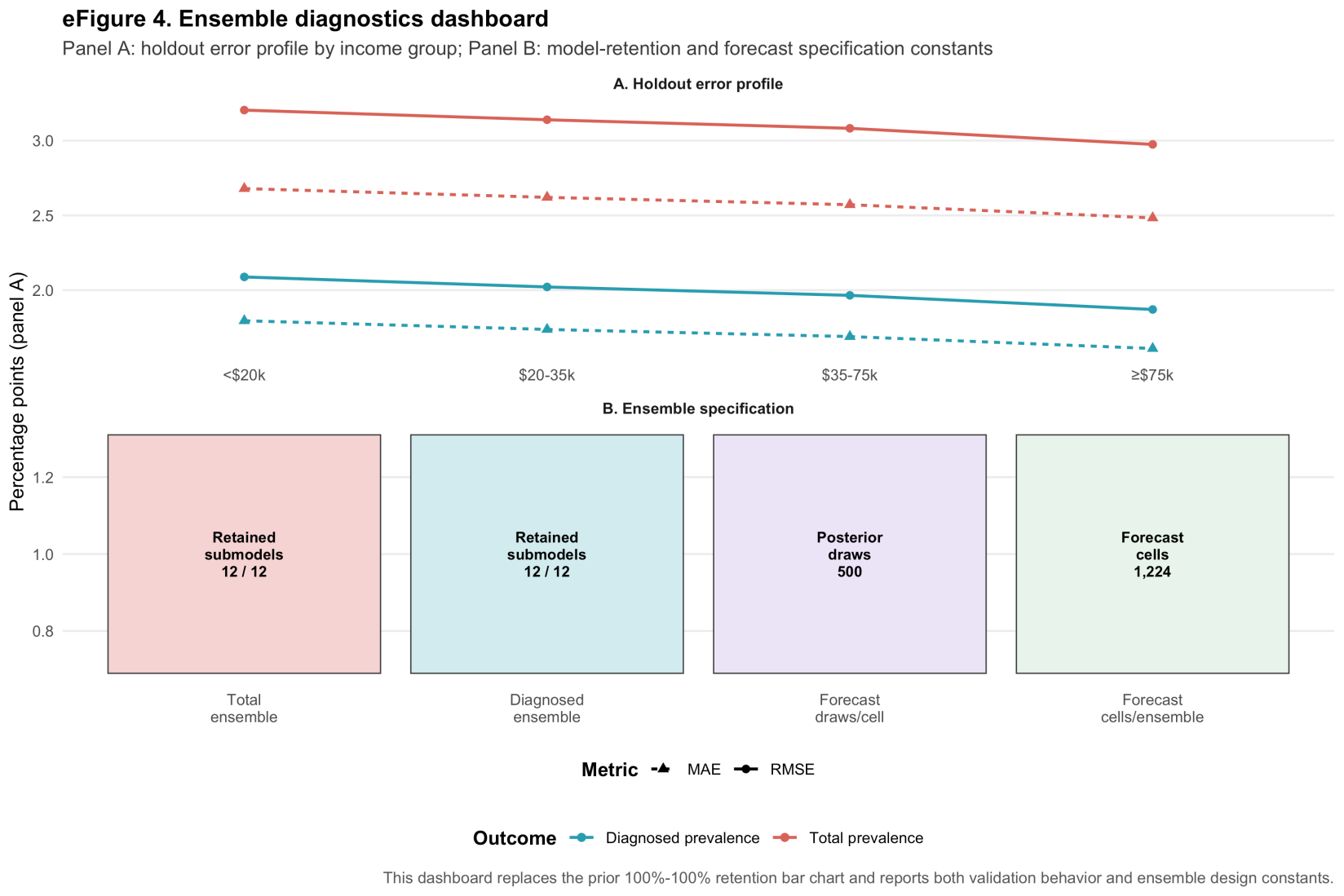

eFigure 5. Validation fit diagnostics by income group

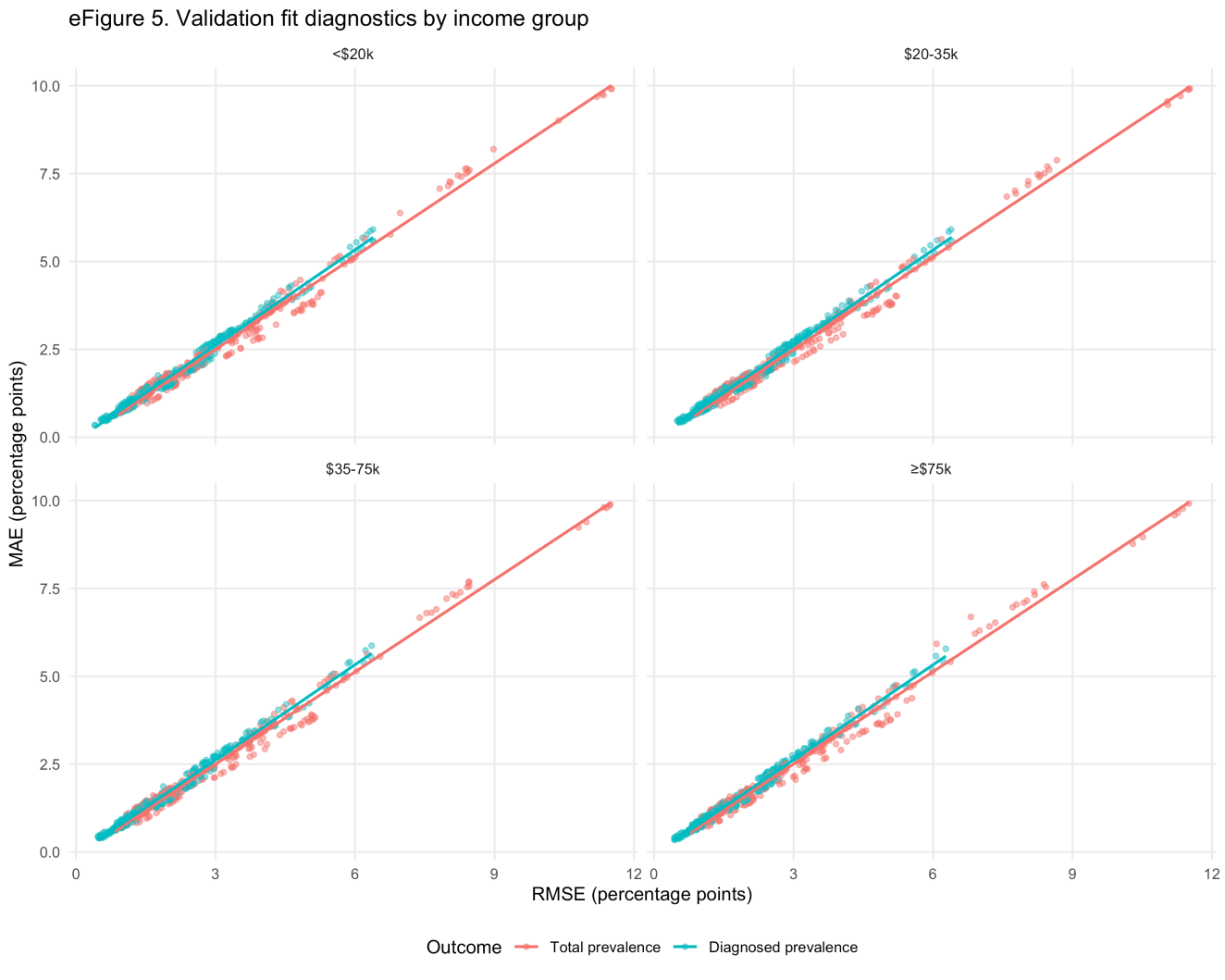

eFigure 6. State-level hypertension trends by income category

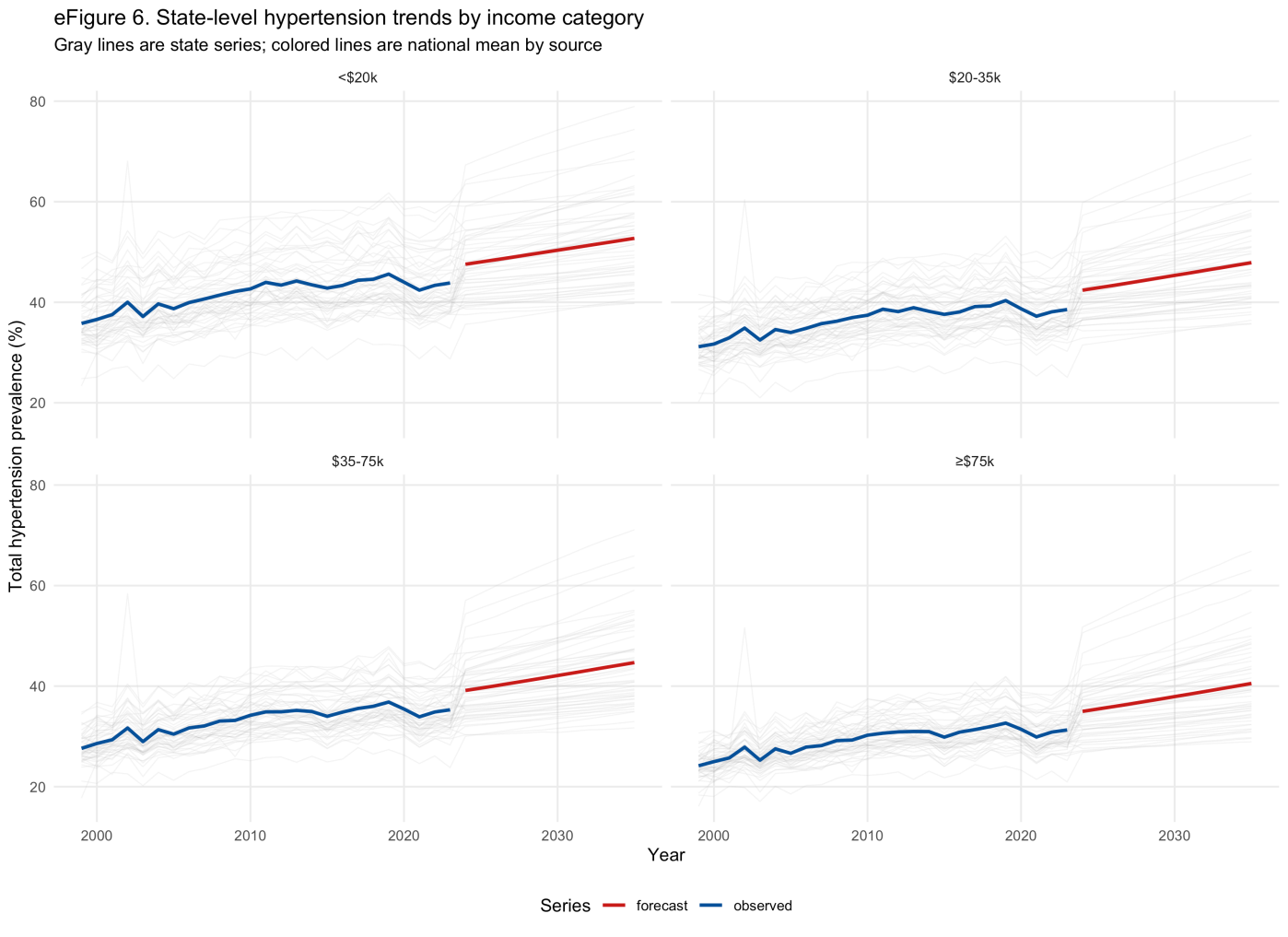

eFigure 7. Medicaid expansion staggered event-study estimates

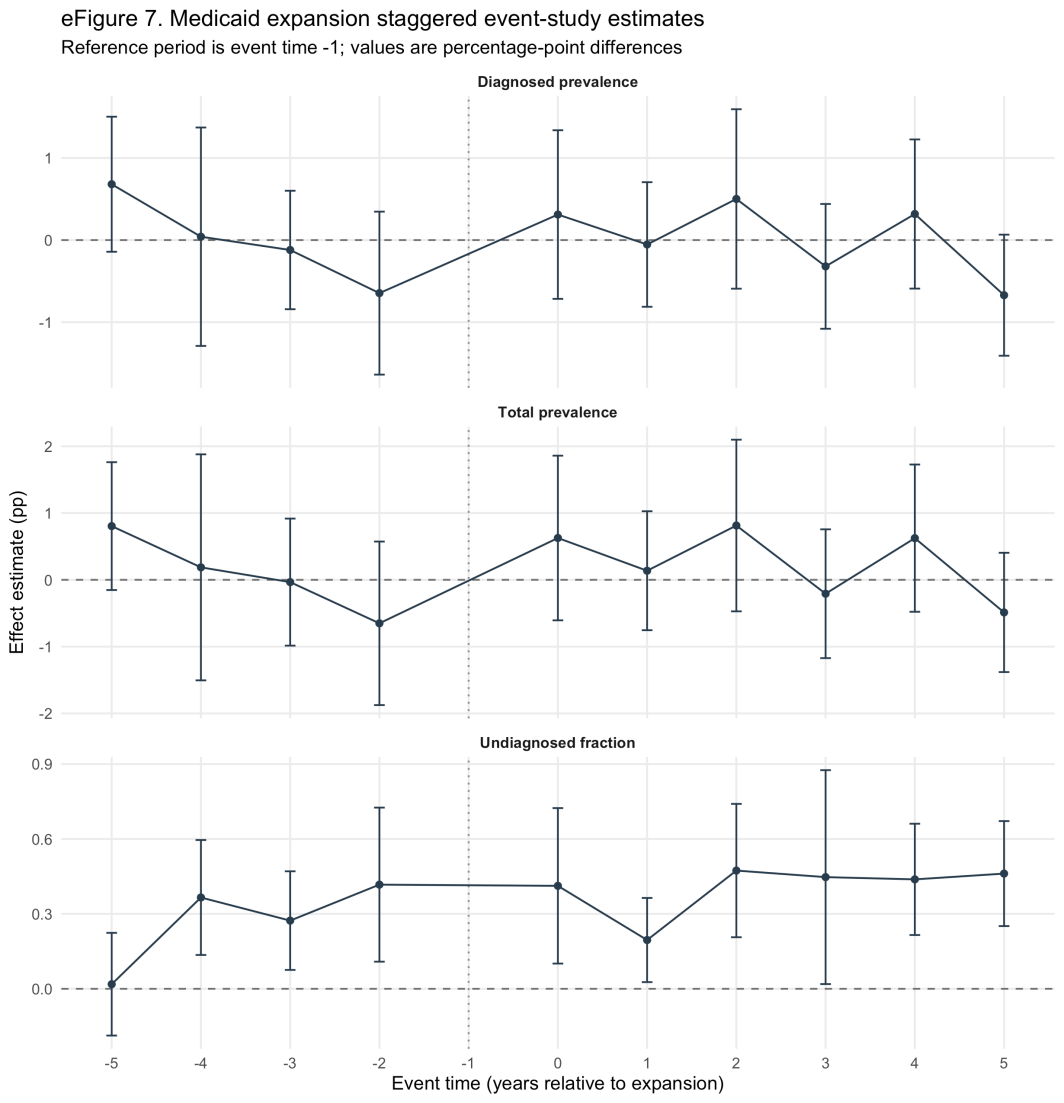

eFigure 8. Birth-cohort trajectories stratified by race/ethnicity, sex, and income category

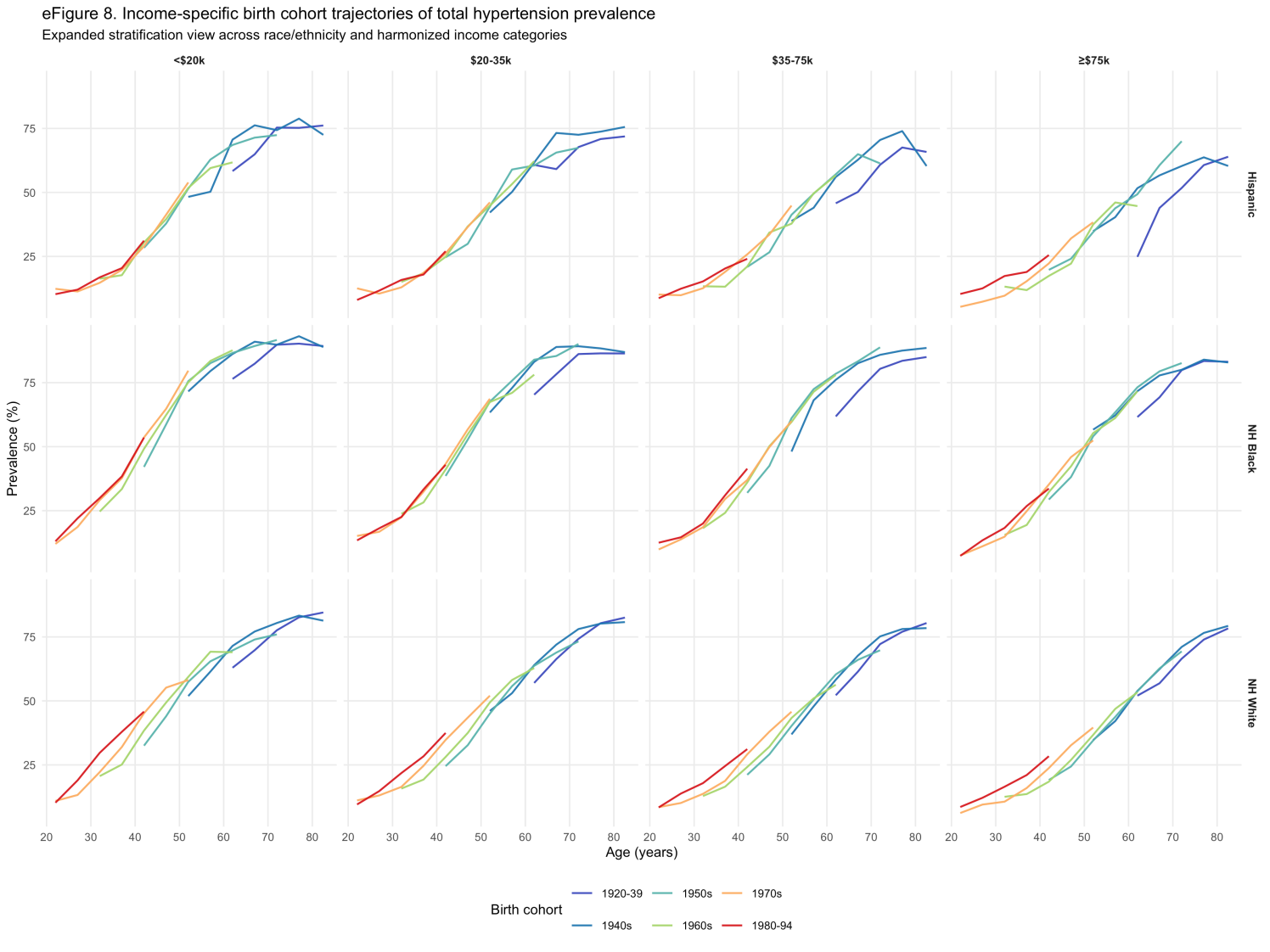

eFigure 9. Change decomposition by income category

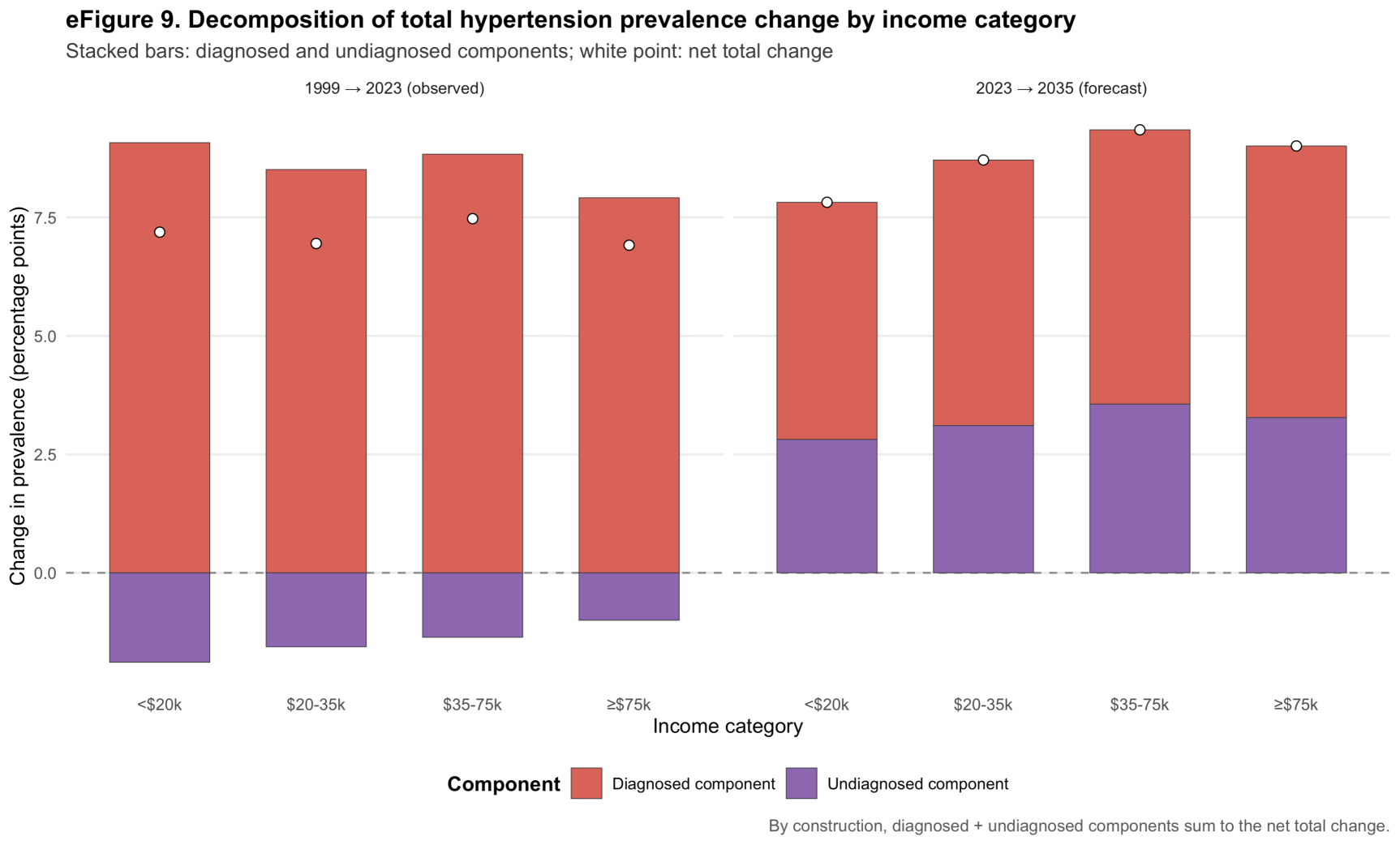

eFigure 10. State-level income gradient map for total hypertension prevalence

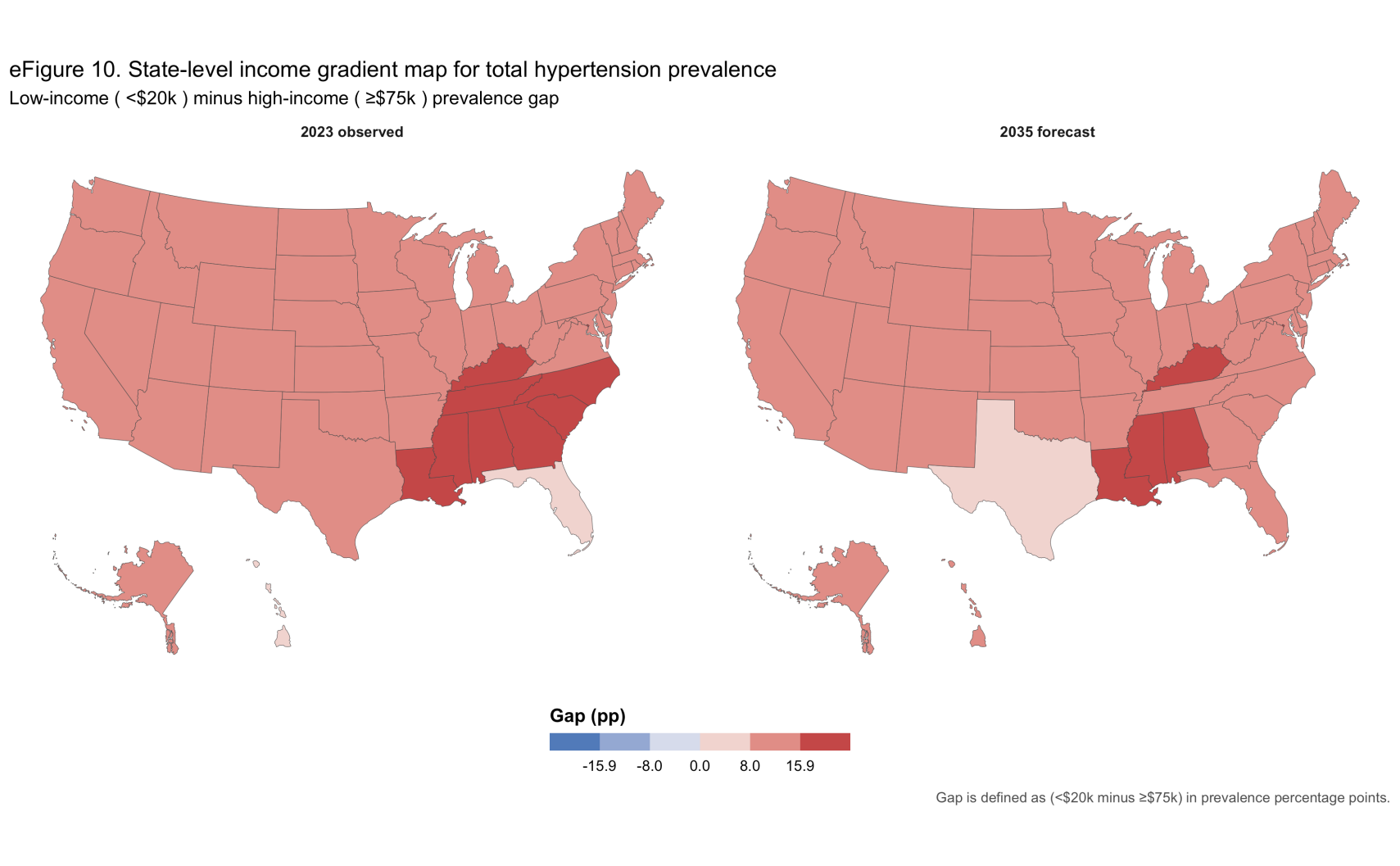

eFigure 11. Medicaid expansion DID heterogeneity by income category

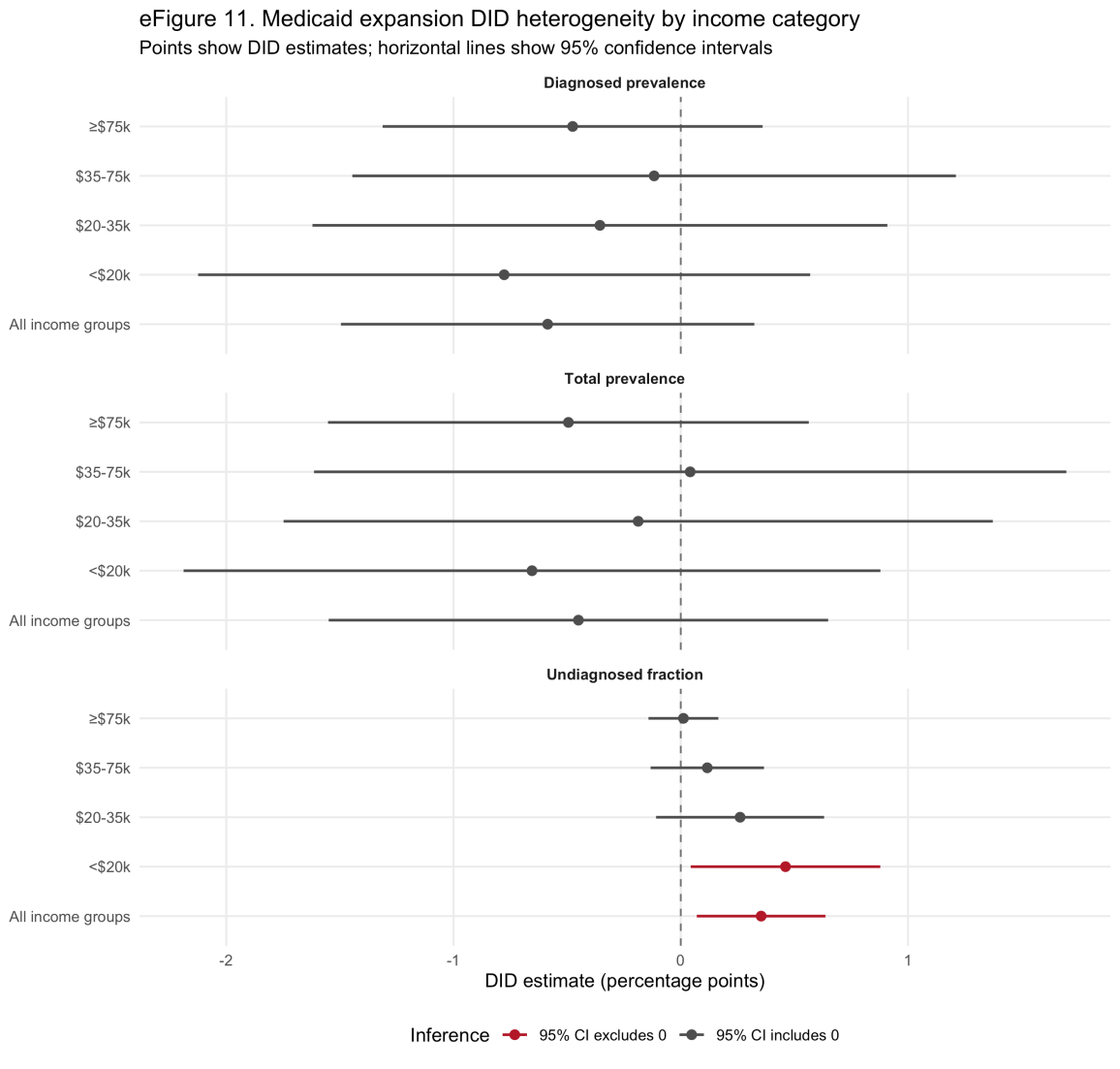

eFigure 12. Calibration bridge (protocol and diagnostic coverage adjustment)

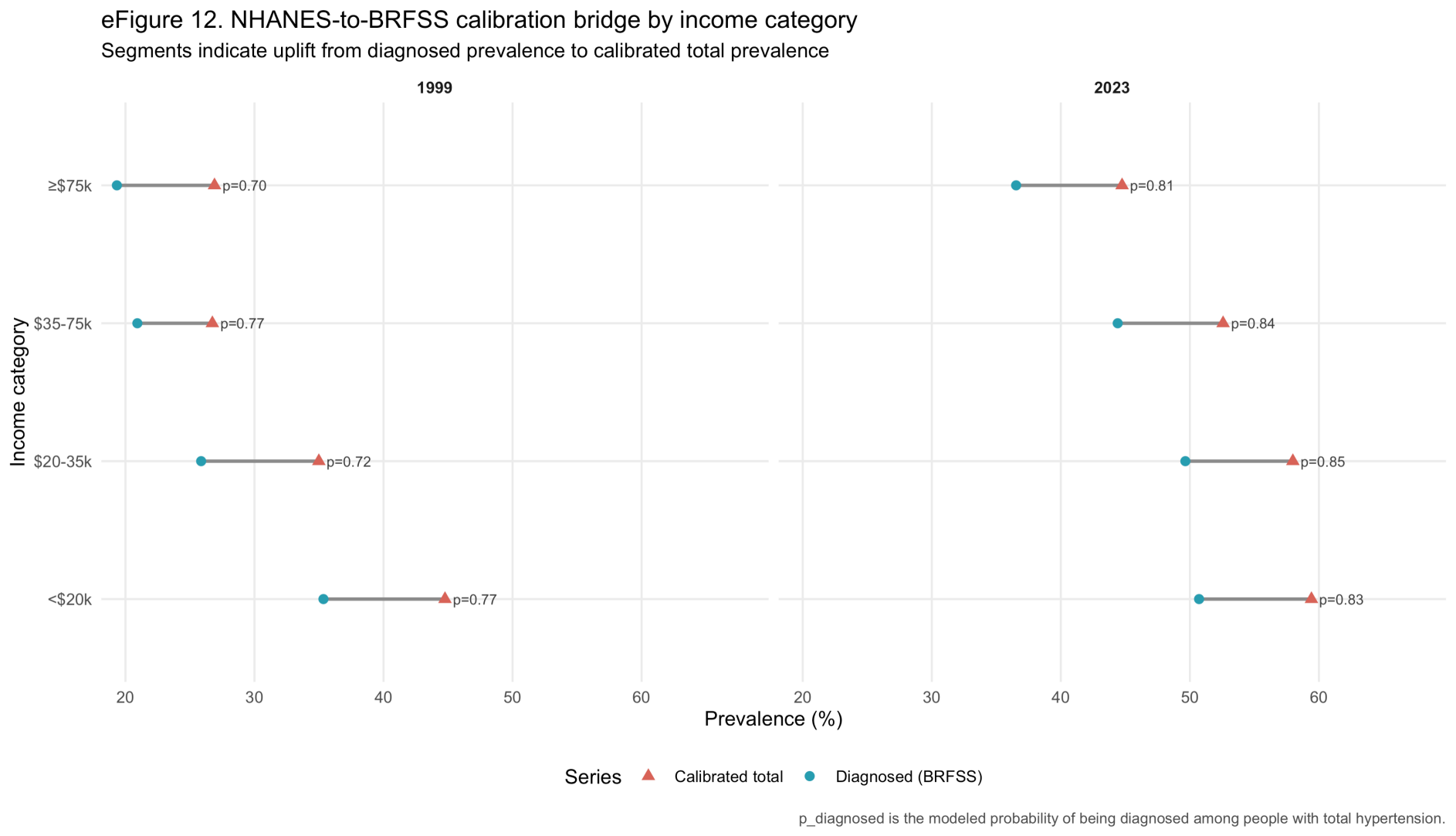

eFigure 13. NH Black minus NH White gap in total hypertension prevalence

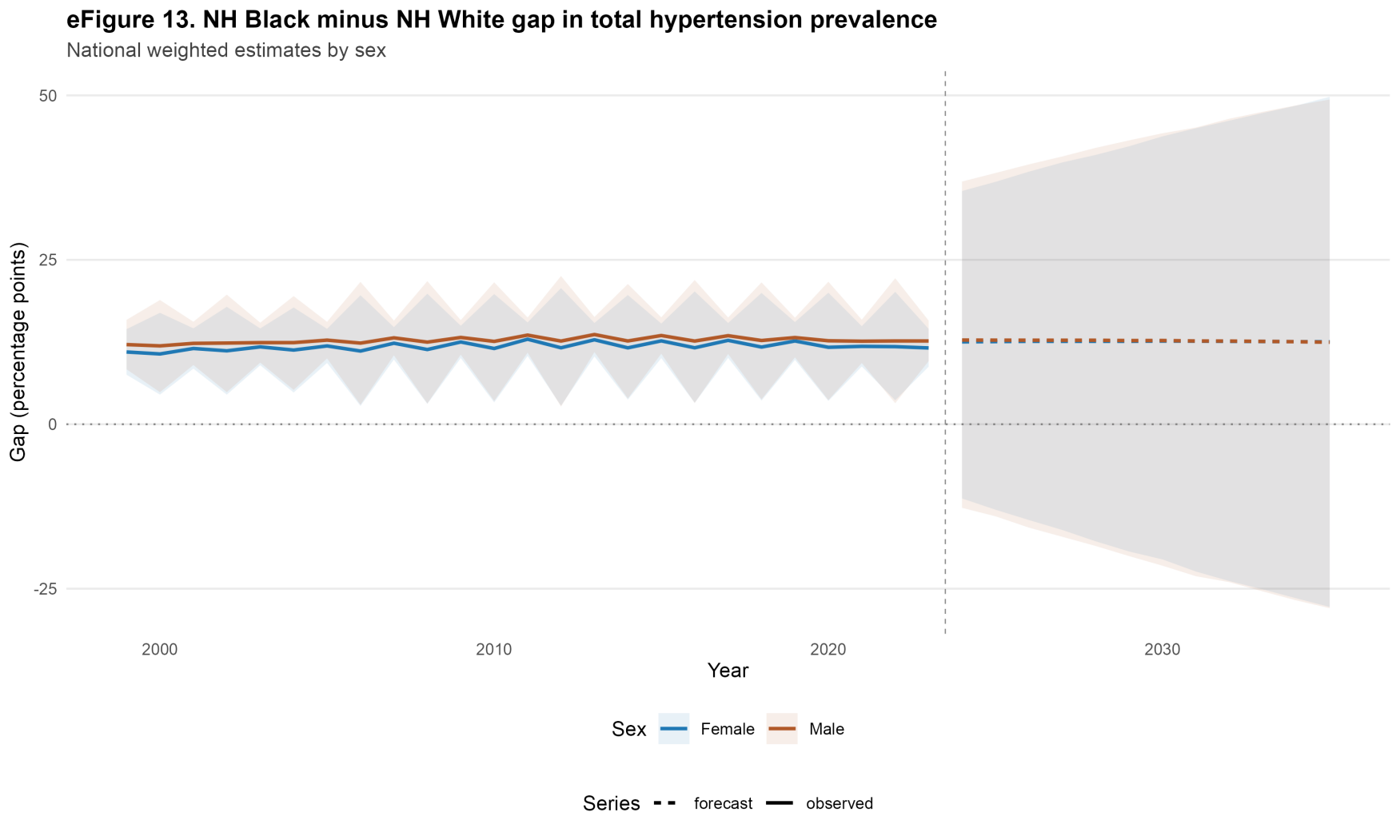

eFigure 14. NH Black minus NH White gap in undiagnosed hypertension fraction

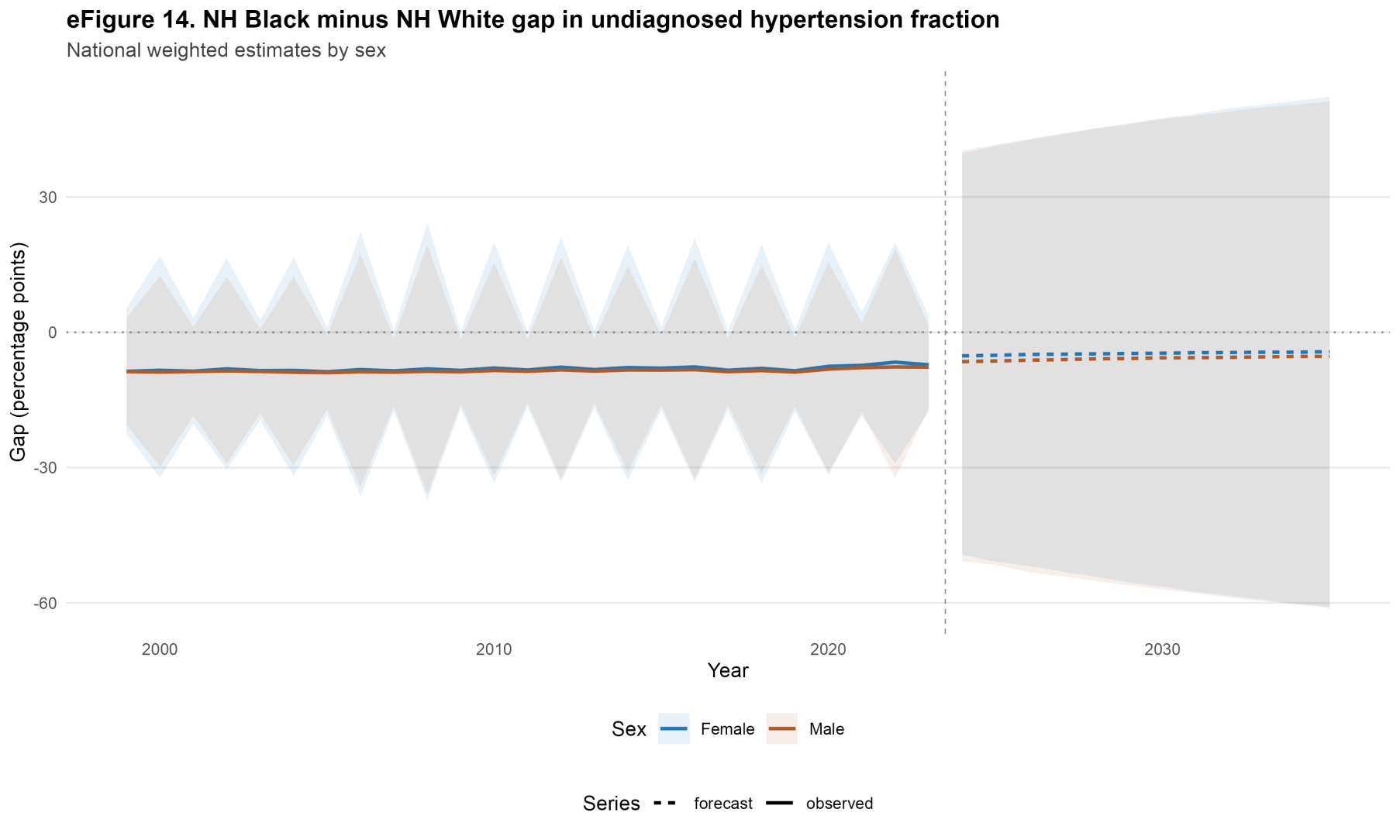

eFigure 15. State map of NH Black minus NH White total-prevalence gap (2023)

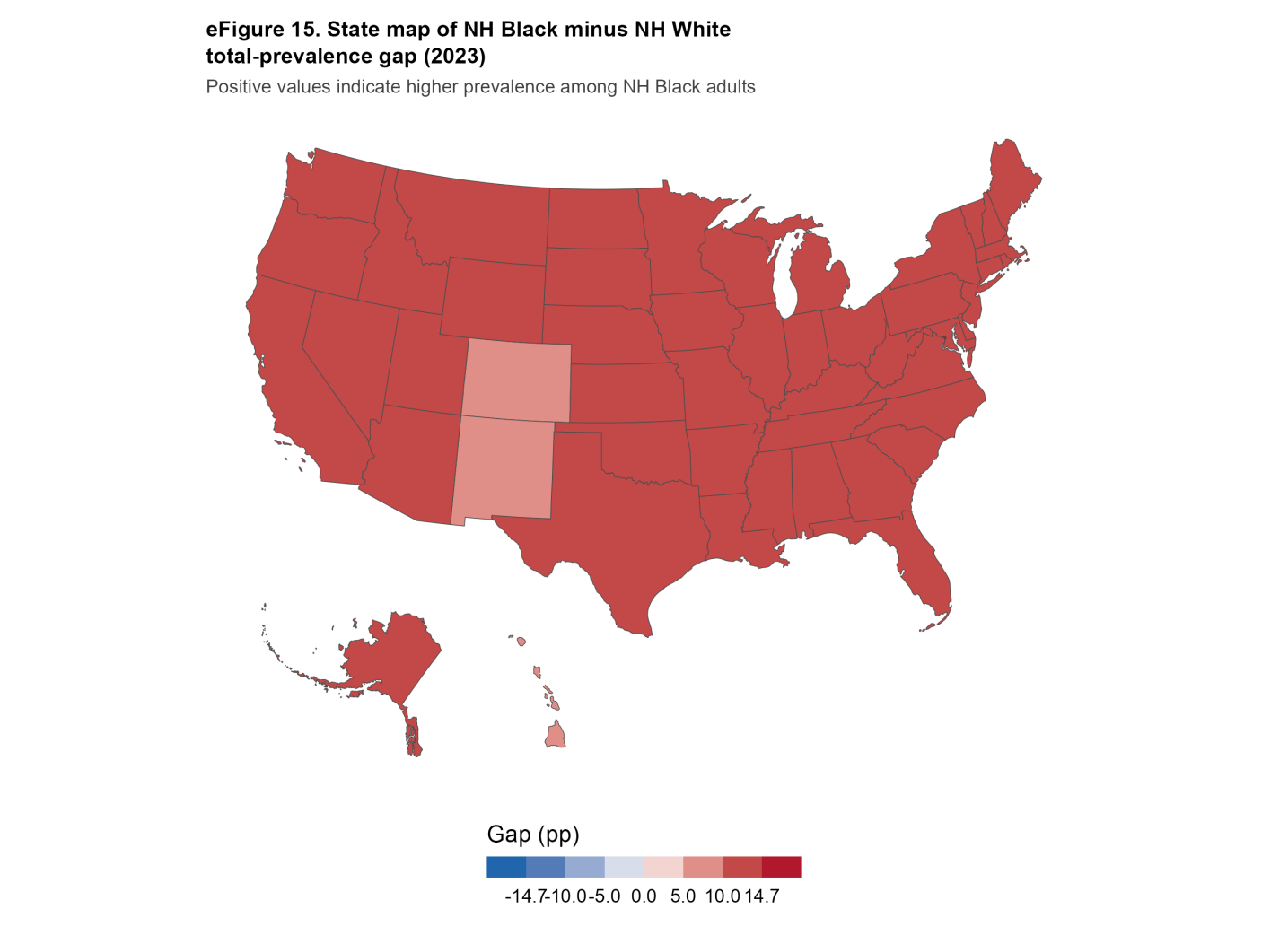

eFigure 16. State map of NH Black minus NH White undiagnosed-fraction gap (2023)

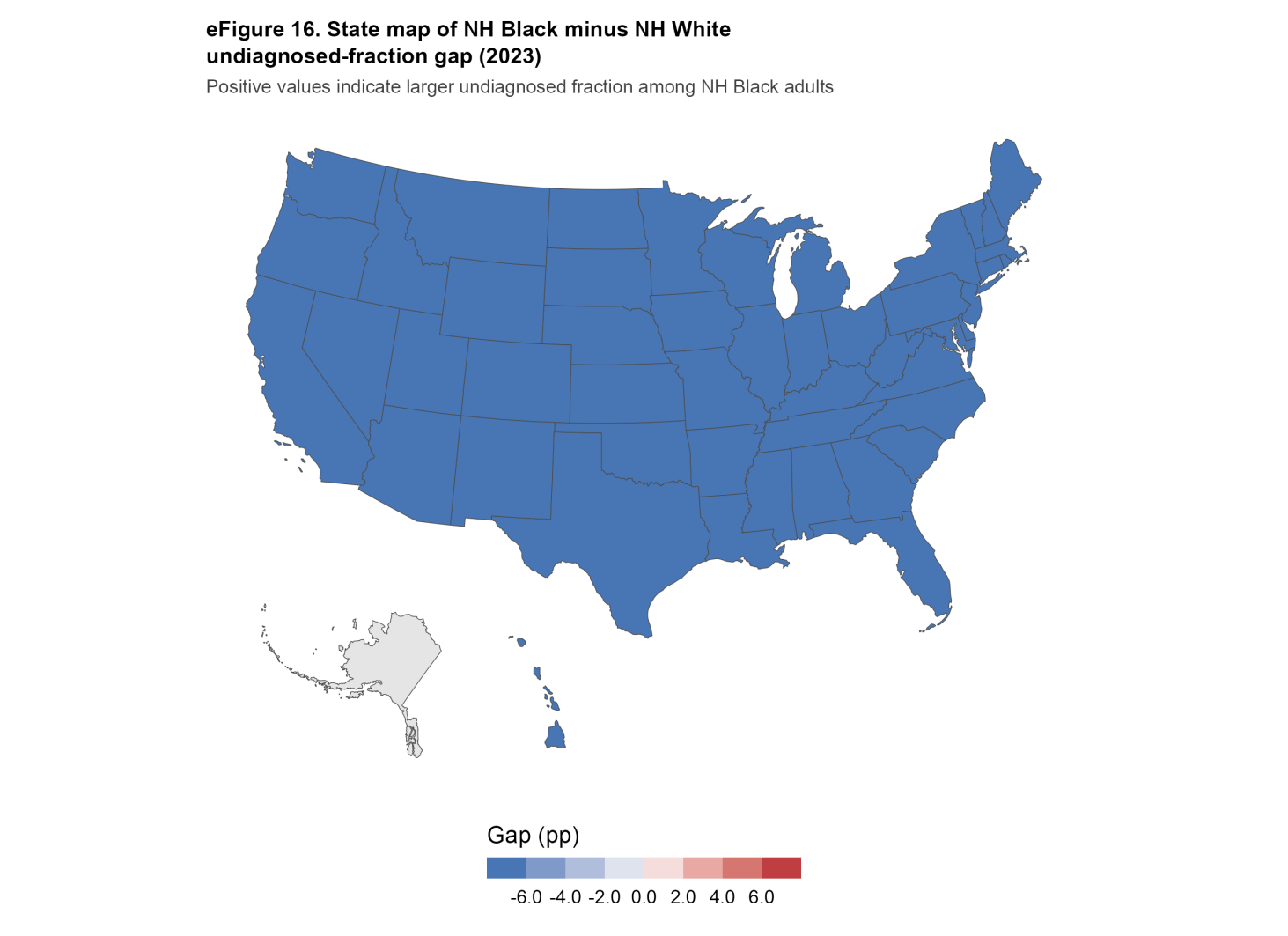

eFigure 17. National trajectory and state heterogeneity of racial disparity gaps

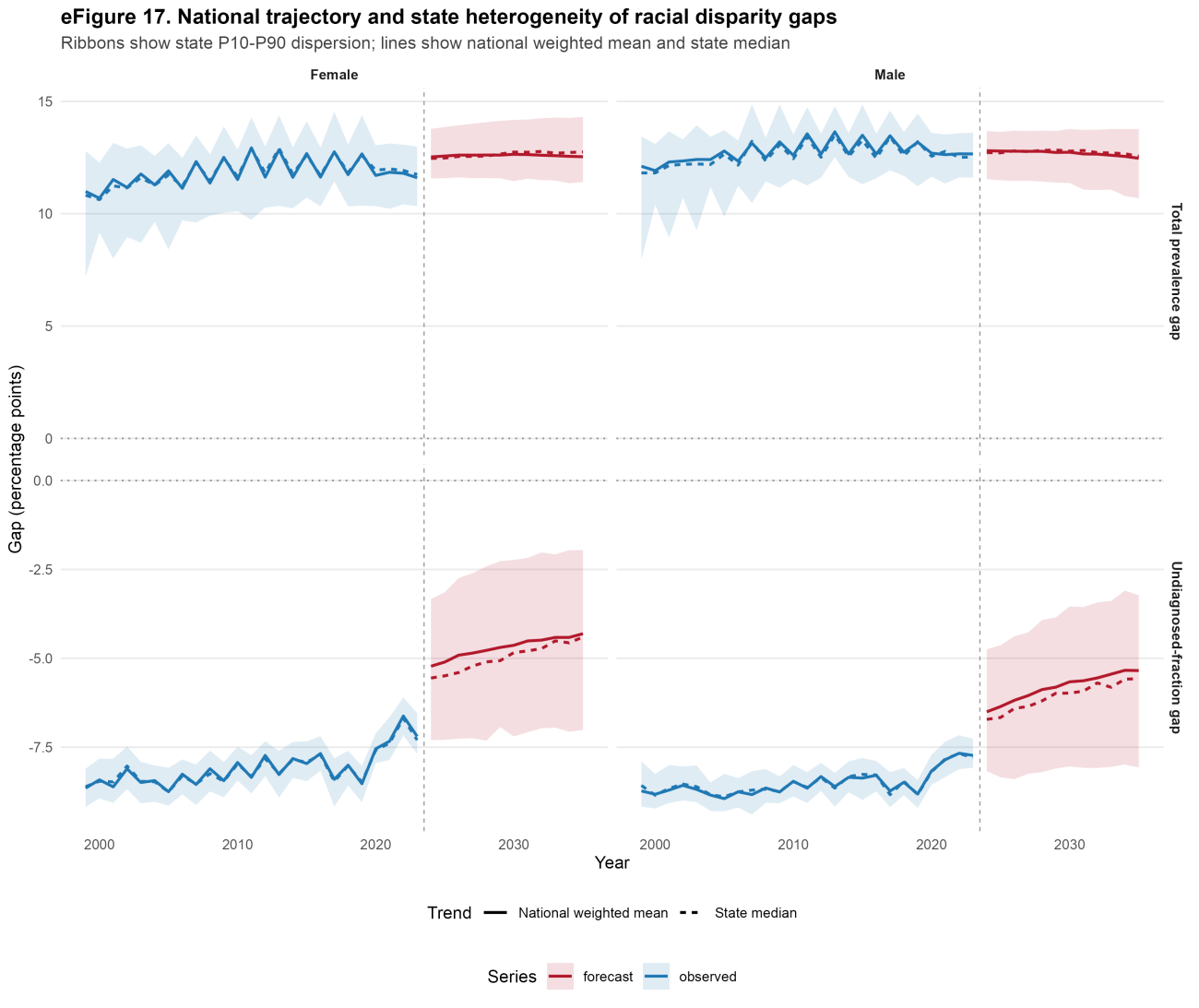
